# Intravenously delivered antibodies VRC01 and VRC01LS to humans partially protect rectal tissue after ex-vivo HIV-1 challenges (HVTN 116)

**DOI:** 10.64898/2026.12.17.26370802

**Authors:** Maria P. Lemos, Yunda Huang, Rena D. Astronomo, Anneta Naidoo, Julie Czartoski, Yiwen Lu, Sujatha Srinivasan, Sandie Thomson, Janine Maenza, Sandeep Narpala, Madhu Prabhakaran, Ollivier Hyrien, Valentin Voillet, Greg J. Mize, Hayley Glantz, Zinhle T. Mgaga, Rebecca A. Gomez, Hunter L. Colegrove, Mike Castro, Bob Lin, Lamar B. Fleming, Tina L. Fiedler, Sean Proll, Christina Ochsenbauer, Phillip Mann, Carmen A Paez, Catherine Orrell, Yashna Singh, Precious Garnett, David N. Fredricks, John R. Mascola, Adrian B. McDermott, Erica Andersen-Nissen, Linda-Gail Bekker, M. Juliana McElrath

## Abstract

Effective concentrations of broadly neutralizing monoclonal antibodies (bn-Abs) are likely needed in the intestinal mucosa for HIV-1 immunoprophylaxis, as the intestine is a major site of exposure and viral replication. The bn-Abs VRC01 and VRC01LS recognize the HIV envelope CD4-binding site, and the LS modification in VRC01LS provides enhanced antibody recycling via the neonatal Fc Receptor (FcRn). In the HVTN 116 phase 1 trial, we evaluated the intestinal biodistribution and function of repeated doses of VRC01 and VRC01LS given intravenously, in both males and females without HIV from USA and South Africa (RSA) (n=53). Both bn-Abs were well-tolerated and did not modify the intestinal microbiome post-infusion. The bn-Abs primarily localized in the lamina propria of rectal tissue in both sexes. The bn-Ab levels in serum, rectal biopsies and semen increased with infusion dose and the presence of LS modification. Also, VRC01 levels varied by participants’ geographic region and their variable number of tandem repeats (VNTR) in the FcRn promoter. VRC01 mediated protection against HIV-1_Bal26_ in ex-vivo rectal explant challenges at 2 weeks post-infusion, whereas VRC01LS protection lasted 24 weeks. However, neither was sufficient against more VRC01-resistant strains, such as HIV-1_1086_. Longer-lived, more potent bn-Abs with greater neutralizing epitope coverage will be needed for effective HIV-1 immunoprophylaxis.

## Introduction

Despite the effectiveness of current HIV-1 prevention tools, 2025 estimates indicate there were 1.2 million new HIV-1 infections, and 41 million people live with HIV.^1^ Several broadly neutralizing monoclonal antibodies (bn-Abs) against HIV-1 have demonstrated safety and tolerability in humans and are considered a promising new strategy for HIV-1 prevention.^2,3^ The bn-Ab VRC01,^2,3^ isolated from a chronic non-progressor, binds the CD4 binding site of the HIV envelope protein (Env). Intravenously administered VRC01 showed no overall protection in two parallel Antibody Mediated Prevention (AMP) efficacy trials; however, there was ∼75% prevention efficacy against VRC01-sensitive HIV-1 strains (IC80<1μg/ml),^4^ suggesting that higher concentrations of more potent and durable bn-Abs may be required for effective HIV prevention. The LS modification to the Fc portion of VRC01 (VRC01LS) improved its durability and could allow for more acceptable and cost-saving dosing schedule.^5,6^

Ideally, in addition to blood, bn-Abs should function at the portals of entry involved in sexual transmission, to prevent initial infection of mucosal HIV target cells and the development of HIV-1 reservoirs.^7^ Protection in the rectal compartment is important to prevent early HIV-1 infection after receptive anal intercourse (RAI), which has 23 times more risk of infection than vaginal sex.^8–10^ We previously demonstrated that infused VRC01 and VRC01LS reach rectal compartments in men,^11^ and infused VRC01 can inhibit rectal HIV-1 replication within 6-13 days of infusion.^12^ However, in the AMP trial, VRC01 was administered multiple times, every two months, and therefore it is important to establish the mucosal pharmacokinetics (PK) and function after repeated infusions – as it would be prescribed for prevention. Furthermore, it is critical to examine its turnover in humans over an extended period, because human bn-Ab accumulation and functionality in tissue after repeated infusions have been difficult to evaluate in non-human primate models due to development of anti-drug antibodies.^13^

To date, the rectal biodistribution of VRC01 and VRC01LS has been evaluated only in males.^11,12^ In the US, RAI is practiced among 32% of heterosexual women at risk of HIV-1, with 41% of infections among women attributed to the practice,^14^ highlighting the importance of the rectal compartment in female transmissions. Other therapeutic antibodies which need to reach the GI tract, such as anti-CD20 and anti-Tumor Necrosis Factor (TNF) Abs, have shown sex-specific differences in pharmacokinetics and efficacy.^15–19^ Interestingly, in the AMP trial, serum VRC01 levels in men who have sex with men (MSM) in the Americas were higher than those of sub-Saharan African women, suggesting also potential sex-specific differences in the turnover of VRC01 and its prevention efficacy.^20,21^ Thus, it is important to establish the biodistribution of HIV-1 bn-Abs in the female rectal mucosa to ensure that prescribed doses lead to effective bn-Ab levels in all HIV-1 ports of entry.

Because the AMP study recruited separately MSM in the Americas and women in sub-Saharan Africa, the effect of sex differences on VRC01 PK was confounded by region and additional genetic, behavioral, and environmental factors.^20^ For example, black individuals in sub-Saharan Africa have higher endogenous IgG antibodies than whites and individuals in western nations,^22,23^ suggesting that infused bn-Abs could have more competition for Fc receptor transport in specific populations. In the intestinal compartment, race and dietary differences among sub-Saharan Africa (high fiber, carbohydrate-rich diets) and the Western Hemisphere (low fiber, fat-rich diets) are associated with microbiome differences,^24–27^ which could modulate intestinal antibody permeability and local inflammation.^28^ Thus, assessing VRC01 and VRC01LS PK in different geographic regions is important to the applicability of bn-Abs for HIV-1 prevention globally.

Multiple studies have demonstrated that humoral immunity can also shape gut microbial diversity.^29–31^ As the LS modification increased long-lasting intestinal VRC01LS levels,^11,12^ and FcRn transport mediates antibody recovery in mucosal surfaces,^32–35^ we wondered if bn-Abs could compete with endogenous antibodies for FcRn recycling, and alter the intestinal microbiome.

In this study we report the longitudinal biodistribution and localization of VRC01 (4 infusions of either 10mg/kg or 30mg/kg, given every two months) and VRC01LS (3 infusions of 30mg/kg, given every three months) in serum and mucosa of healthy adults without HIV. We compared VRC01 PK in the serum and rectal compartments of females and males, and among participants from two geographic locations (USA and RSA). We examined the safety and tolerability of the infusions and evaluated potential post-infusion changes in the intestinal microbiome. We assessed VRC01 accumulation in mucosal secretions after multiple infusions. Lastly, we examined the ability of the bn-Abs that reach rectal tissue to prevent HIV-1 replication in an ex-vivo explant challenge model. Collectively, our findings support the development of LS-modified potent bn-Abs as a strategy to facilitate longer dosing intervals and the maintenance of protective bn-Ab levels in the rectal compartment.

## Methods

### EXPERIMENTAL MODEL AND STUDY PARTICIPANT DETAILS

#### Study Design

HVTN 116 was a phase 1, randomized, open-label study (Clinicaltrials.gov NCT02797171) with 5 study groups in which Groups 1-3 and Groups 4-5 were randomized separately. Participants in Groups 1-3 received multiple intravenous administrations of VRC01 (Group 1, 10mg/kg every 2 months and Group 2, 30mg/kg every 2 months) or VRC01LS (Group 3, 30mg/kg every 3 months), while participants in Groups 4 and 5 received a single intravenous administration of VRC01 or VRC01LS and have been previously described.^11^

Study participants enrolled at the Seattle and Cape Town clinical sites, who were not living with HIV and who had a low likelihood of HIV acquisition, were randomly assigned initially to Groups 1, 2, or 3 in a 1:1:1 ratio stratified by sex (Figure 1). Then, due to network prioritization, Group 3 was closed to enrollment after 7 participants had enrolled (n=4 males, n=3 females), and randomization continued in a ratio of 1:1 into Groups 1 and 2, stratified by sex. Groups 1 and 2 each enrolled 23 participants (n=10 males, n=13 females).

**Figure 1.**
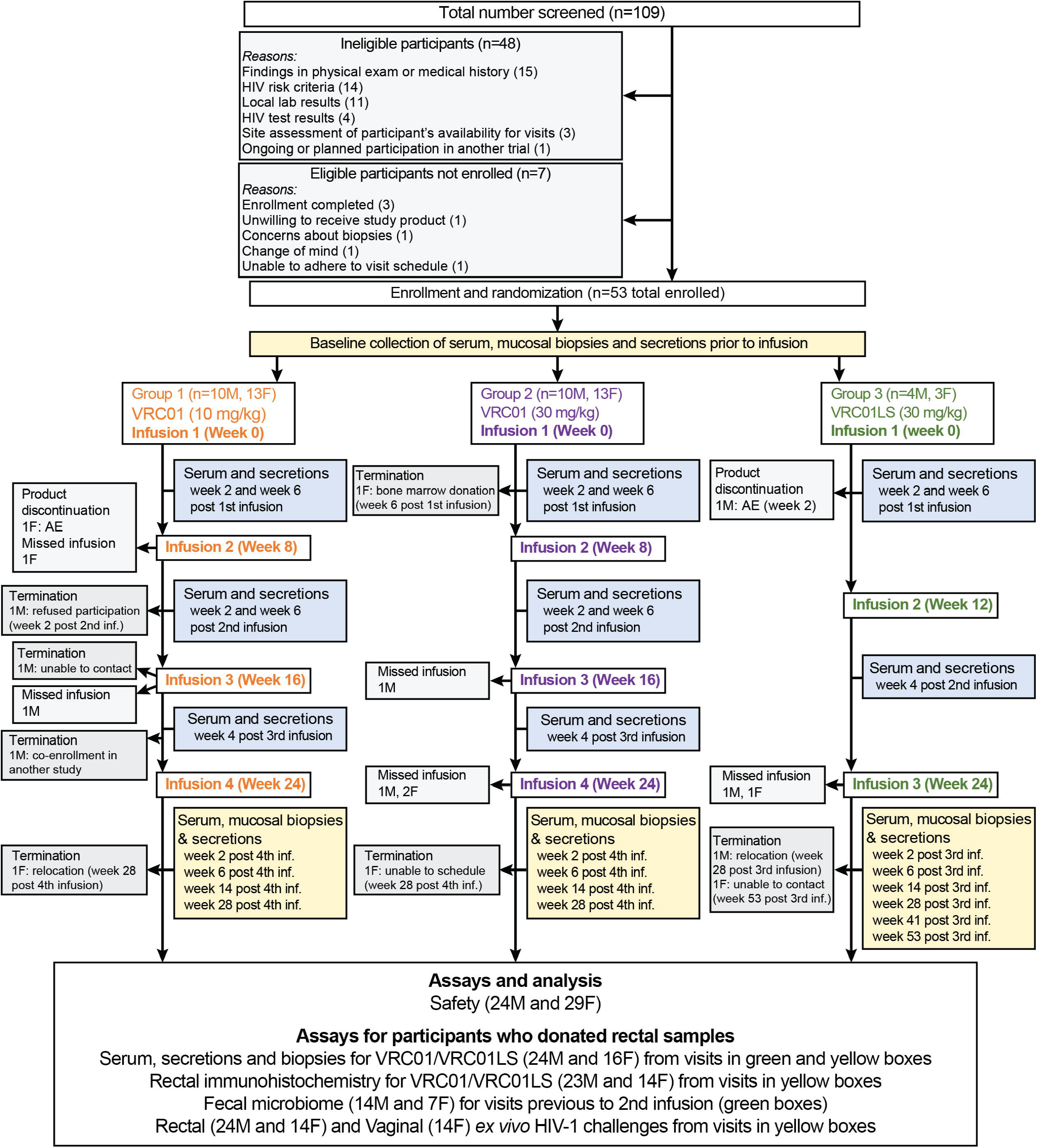
CONSORT diagram summarizing HVTN 116 study conduct of Groups 1,2,3. Study participants were randomized by sex (males M; females F) to three multiple infusion groups: Group 1 receiving 10mg/kg of VRC01 4× at two-month intervals (orange), Group 2 receiving 30mg/kg VRC01 4× at two-month intervals (purple) and Group 3 receiving VRC01LS 30mg/kg 3× at three-month intervals (dark green). Infusions in each group are depicted in blue boxes, with times post-enrollment in parenthesis. Serum and secretion collection timepoints are depicted in green boxes. Serum, secretions and biopsy collections are depicted in yellow boxes. Product discontinuations and missed infusions are depicted in light gray boxes. Participants not completing the study are depicted in dark gray boxes as either ineligible for the study, eligible but not enrolled, or terminated after receiving at least one bn-Ab infusion.

**Figure 2.**
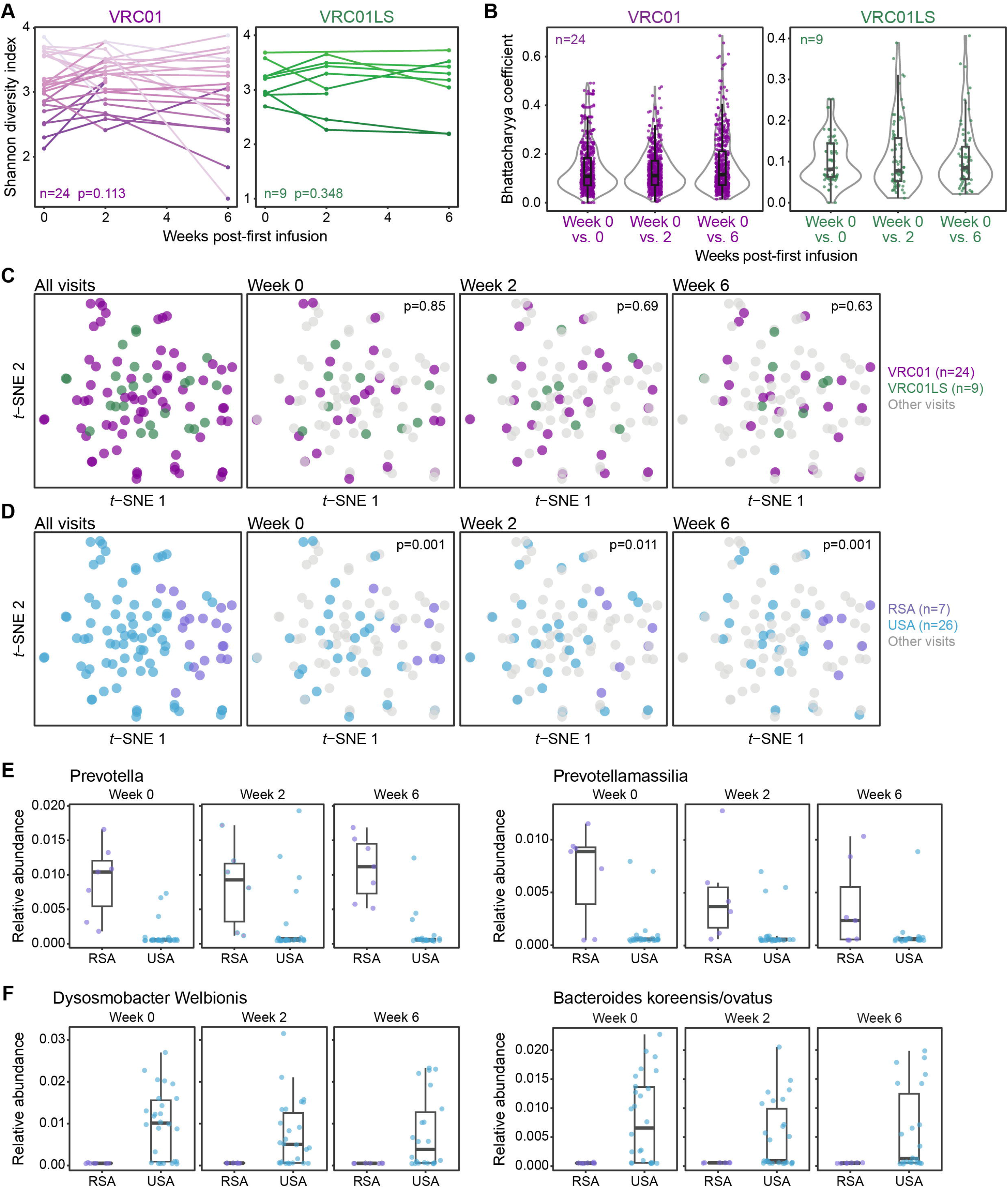
Intestinal microbiome evaluation and comparisons before and after receiving 30mg/kg of VRC01 and or VRC01LS. For each participant donating rectal samples, stool microbiome was sequenced before (baseline, week 0) and six weeks after receiving one infusion of VRC01 30mg/kg (each individual is a different shade of purple) or VRC01LS 30mg/kg (each individual is a different shade of green). A) Microbial Alpha diversity (Shannon’s Diversity index). P-values test for an effect of time after receiving VRC01 (purple) or VRC01LS (green). B) Microbial beta diversity (Bhattacharyya coefficient). The coefficient compares diversity from the baseline to itself, 2 and 6 week post-infusion timepoints. C) *T*-distributed Stochastic neighbor embedding (*t*-SNE) plots to visualize the microbiome composition of VRC01 and VRC01LS recipients. P-values are from permanova comparing VRC01 to VRC01LS. D) *t*-SNE plots to visualize the microbiome composition of USA (blue) and RSA (teal) participants. P-values are from permanova comparing USA and RSA. E) Examples of bacterial species uniquely abundant in RSA included *Prevotella* and *Prevotellamassilia*. F) Examples of bacterial species uniquely abundant in the USA microbiomes include *Dysosmobacter welbionis* and *Ruminococcus torques.* The graphs in E and F show relative abundance of the four out of 13 species that differ the most in USA vs. RSA (based on smallest adjusted p-values), separated by country and study week.

Blood and mucosal collections had two-week windows (baseline, 1-2, 5-6, 13-14, 27-28, 40-41 and 52-53 weeks post-infusion); for simplicity, these intervals are referred as 0, 2, 6, 14, 28, 41 and 53 weeks, respectively. VRC01 recipients donated blood and mucosal secretions 2 weeks before product administration (Week 0); at 2 and 6 weeks post 1^st^ infusion; at 2 and 6 weeks post 2^nd^ infusion; 4 weeks post 3^rd^ infusion; and at 2, 6, 14, and 28 weeks post-last infusion. Mucosal biopsies were collected at week 0 and at 2, 6, 14, and 28 weeks post-last infusion. VRC01LS recipients donated blood and mucosal secretions 2 weeks before product administration (Week 0); at 2 and 6 weeks post 1^st^ infusion; at 4 weeks post 2^nd^ infusion; and at 2, 6, 14, 28, 41 and 53 weeks post-last infusion. Mucosal tissue biopsies were collected at week 0 and at 2, 6, 14, 28, 41 and 53 weeks post-last infusion. The longer follow up of this group was designed in anticipation of the longer half-life of VRC01LS in blood.^5^

#### Participants

We enrolled a total of 53 participants into the multiple infusion groups between April 2017 and June 2018. Enrollment criteria included being 18 to 50 years old; weighing <115 kg; presently in general good health; having a low likelihood for HIV acquisition; and not receiving other investigational drugs or antibody treatments. For participants donating rectal biopsies, eligibility required not having hemorrhoids, not using anti-thrombotics, not having signs or symptoms of genital or rectal infection at the time of sampling, and agreeing to abstain from anal intercourse for 48 hours prior to sampling and 5 days afterwards. For participants donating cervicovaginal samples, eligibility required either a normal or atypical squamous cells of undetermined significance (ASCUS) Pap smear within the past 3 years, no signs and symptoms of genital infection at the time of mucosal sampling, and agreement to abstain from vaginal intercourse for 48 hours prior to sampling and 7 days afterwards. Those who were pregnant, breastfeeding, had a previous hysterectomy, could not tolerate the procedures, were not using effective contraceptives or were experiencing menopause were excluded from the trial. Additional inclusion and exclusion criteria are described in detail in the Supplementary Information (Protocol). Enrolled participants’ age, sex, race and ethnicity are listed on Table S1. Socio-economic information was not collected.

#### Interventions

VRC01 (VRC-HIVMAB060-00-AB) and VRC01LS (VRC-HIVMAB080-00-AB) were formulated at 100 ± 10 mg/ml in a buffer composed of 25 mM sodium citrate, 50 mM sodium chloride, and 150 mM L-arginine hydrochloride, pH 5.8. Intravenous infusions were typically administered over approximately 15-60 minutes, as described previously.^5,36^

#### Outcomes

The prespecified clinical objectives of the study were to evaluate the safety and tolerability of VRC01/VRC01LS bn-Ab administered through IV infusion (primary). Safety endpoints were local and systemic reactogenicity, laboratory measures of safety, and adverse events (AEs).

The laboratory objectives were: 1) to evaluate the PK of VRC01 (primary) and VRC01LS (exploratory, due to enrollment cap) in serum versus each mucosal compartment for each sex throughout the study timepoints; 2) to evaluate the ability of the *in vivo*–infused VRC01/VRC01LS antibodies to inhibit HIV-1 infection in rectal explants (secondary); 3) To compare the levels of VRC01LS in serum, mucosal secretions, and mucosal tissues to those of VRC01at the 30mg/kg dose level (secondary); 4) to examine the rectal distribution of VRC01/VRC01LS in mucosal biopsies (exploratory); 5) to assess the relationship between neonatal Fc receptor genotypes and VRC01 pharmacokinetics (exploratory) and 6) to assess any intestinal microbiome changes after VRC01 and VRC01LS infusions (exploratory).

#### Ethics Approvals

Informed written consent was obtained from all participants prior to enrollment. The Institutional Review Boards at University of Cape Town Faculty of Health Sciences (391/2016), US NIH Vaccine Research Center (IR8023) and Fred Hutchinson Cancer Center (IR8447) approved all studies and procedures. Study participants were compensated for their time and transport to the clinic.

### METHOD DETAILS

#### Sample Size, Randomization and Blinding

The planned sample size provided reasonable precision to address the primary objectives of the study. For the evaluation of safety, with a group size of n=23, there is a 95% chance of observing at least 1 adverse event if the true rate is 14.31% or higher. For the evaluation of correlations of VRC01 levels in serum and mucosal compartments, there is 88% power to detect a correlation of 0.6 or higher with a sample size of n=23. There is 72% power to detect a correlation of 0.7 or higher with a sample size of n=10. As described above, due to network prioritization, the sample size for the VRC01LS group was reduced after the protocol had initiated enrollment.

The randomization across Groups 1-3 were stratified by sex and done in blocks of 2. When enrollment to Group 3 was capped, participants were randomized to either Group 1 and 2. The randomization sequence was computer-generated from random numbers in blocks of 2 stratified on sex. Randomization numbers were provided to each HVTN clinical research site pharmacist through the Statistical Data Monitoring Center (SDMC) to determine treatment. The study was open label, but laboratory staff conducting the assays were blinded to treatment assignment and time post-infusion.

#### Clinical Assessments

Clinical laboratory testing included complete blood counts, chemistry panel, urine protein, hemoglobin and glucose at screening. HIV-1 serology, Hepatitis B/C virus, syphilis, Chlamydia, Gonorrhea, Trichomonas, bacterial vaginosis and HSV testing was conducted prior to product administration.

To assess safety, blood counts and chemistry panel were conducted at 2 weeks after each infusion, and at 13-14 weeks post-last infusion (VRC01 groups) or 40-41 weeks post-last infusion (VRC01LS). For safety endpoints, participants were monitored for type 1 hypersensitivity reactions, cytokine release syndrome, and serum sickness during and after infusion. Reactogenicity assessments were performed before and 25-60 minutes after IV infusion. Systemic and local reactogenicity was monitored for 3 days after infusion. All reactogenicity symptoms and adverse events (AEs) were graded for the study duration according to the National Institute of Allergy and Infectious Diseases, Division of AIDS Table for Grading the Severity of Adult and Pediatric Adverse Events, Corrected Version 2.1, July 2017.

During the study, HIV serology was repeated every 6 months. Trichomonas, bacterial vaginosis and urine, vaginal and rectal chlamydia and gonorrhea testing by PCR were assessed every 3 months. Sexually transmitted infections and yeast infection testing were conducted at other mucosal collection visits when clinically indicated. Pregnancy testing was conducted before all infusions and mucosal collections.

#### Serum Collection and Processing

Peripheral blood was drawn into BD Vacutainer serum separator tubes. Blood serum without dilution was harvested by centrifugation, and stored in aliquots at −80°C.

#### Blood Collections

Blood was collected in tubes containing citric acid, sodium citrate and dextrose (ACD). Peripheral blood mononuclear cells (PBMC) were isolated according to the HIV AIDS Network Coordination (HANC) standard procedures, on a separator gradient that creates a PBMC layer by centrifugation. PBMC were counted, resuspended in heat inactivated fetal bovine serum (Geminibio, CA USA) with 10% Dimethyl sulfoxide (Thermofisher) and cryopreserved slowly. Cryopreserved PBMC were maintained in liquid nitrogen tanks until use for FcRn sequencing.

#### Anti-drug Antibodies (ADA)

Anti-VRC01 and anti-VRC01LS antibodies were measured by using the Meso Scale Discovery (MSD) platform via electro-chemiluminescence (ECL) as described.^5,37^ In the tier 1 ADA, serum samples were incubated at 1:4 in-well dilution with optimized concentrations of biotinylated and SULFO-TAG labeled bn-Ab (VRC01 or VRC01LS) at 37°C for 2 hours. Samples were transferred to a previously blocked Streptavidin-coated MSD plate and incubated for 3 hours at room temperature on a plate shaker. Plates were washed on an automated plate washer, read-buffer was added, and samples were evaluated with the MSD Sector Imager S600 reader. Mean ECL signals from replicate wells were assessed against the predetermined tier 1 positivity cut points for the assay. The tier 1 positivity cut points were established by evaluating a naïve population for the range of ECL above normal background.

Tier 1 positive samples were further evaluated in Tier 2 ADA assay. In the tier 2 assay, the samples were pre-incubated with and without the unlabeled bn-Ab (VRC01 or VRC01LS) and subsequently tested in the same assay procedure as tier 1 ADA. The % reduction of signal in the presence of unlabeled therapeutic bn-Ab was calculated and evaluated against the predetermined tier 2 positivity cut points. The tier 2 positivity cut points were established by evaluating a naïve population for the % reduction of ECL above normal background.

A tier 3 confirmatory HIV neutralization assay was used to functionally characterize the ADA in any samples that were tier 2 positive. In this assay, the bn-Ab (VRC01 or VRC01LS) was spiked at IC80 concentration (80% neutralization of target virus) into test sample. Any neutralization readout lower than 50% (reportable IC50 titer) neutralized by the spiked sample was reported as ADA positive indicating that the ADA in the sample interferes with the function of VRC01 or VRC01LS. If the bn-Ab spiked sample had a neutralization readout higher than 50%, this suggests that the ADA present in the test sample does not inhibit the functionality of the bn-Ab.

Of 23 participants enrolled in the 10mg/kg VRC01 x4, 18 had samples available at 28 weeks post-last infusion for ADA testing. Of 23 participants enrolled in the 30mg/kg VRC01 x4, 21 had samples available at 28 weeks post-last infusion for testing. Of 7 participants enrolled in the 30mg/kg VRC01LS x3, 4 had samples available at 28 weeks post-last infusion for testing.

#### Isolation of DNA from PBMC

Cryopreserved PBMC were thawed in R10 [RPMI 1640 (GibcoBRL, NY, USA) containing 10% FCS (Gemini Bioproducts, CA, USA), 2 mM l-glutamine (GibcoBRL), 100 U/ml penicillin G, 100 μg/ml streptomycin sulfate (GibcoBRL)], washed twice and counted using the Muse Cell Analyzer (Cytek Biosciences, CA, USA. The cells (10-20 million) were resuspended in 1 ml of PBS and genomic DNA was isolated using the QIAamp Blood Midi Kit (Qiagen, CA, USA). DNA integrity using the genomic DNA Screentape kit (Agilent, CA, USA) on an Agilent 4200 Tapestation (Agilent) and by Nanodrop spectrophotometry (Thermofisher, USA). Samples with at least 200 μg of DNA, a RIN >7, OD260/280 ratio >1.6 were used for sequencing.

#### FcRn Genotyping

*FcR* typing was carried out using the ScisGo-FCR-IGHG-v4 typing kits (Scisco Genetics, Inc., Seattle, WA) following the manufacturer protocols. Briefly, the method employs an amplicon-based 2-stage PCR, followed by sample pooling and sequencing using a MiSeq v2 PE50 (Illumina, San Diego, CA). FcRn genotyping was conducted using next generation targeted sequencing (NGTS) technology with PBMC samples. Each distinct lot and shipment of kits was tested using a control panel of DNAs and the results validated in accord with ASHI standards and practice (https://www.ashi-hla.org/page/standards). Each 96-sample plate typed was populated with positive and negative controls placed strategically to identify the orientation and origin of the plate. Duplicate study samples were arranged on different plates as additional confirmation of plate structures. All control and duplicate study sample genotypes and their positions on the individual plates were validated upon typing. The FcR protocol yielded FcR single nucleotide variant (SNV) detection of all known alleles of the FcR panel, as well as VNTRs.

#### Semen Collection and Processing

Participants’ ejaculate was placed in a urine cup, mixed with 2.5 ml of RHLPSN media (RPMI 1640 with 25mM HEPES buffer and L-glutamine [Gibco] 100 U/ml penicillin and 100 U/ml streptomycin, 200 U/ml of nystatin [Sigma]), and transported on ice.^38^ Within 3 hours of collection, semen was allowed to liquify for 20 min at room temperature, then centrifuged at 800 × g for 10 min to separate spermatozoids from the fluid. The fluid was collected, received Protease inhibitor Cocktail I (PI1; Calbiotech) to a final concentration of 1X, and was aliquoted and stored at −80°C until assayed.

#### Rectal Secretion Collection and Processing

Participants were instructed to abstain from use of any rectal or perianal products for 48 hours prior to the study visit to prevent any mucosal injury. To collect secretions, an OriCol balloon device (Origin Sciences) was inflated to 30cc inside the rectum, held for 10 seconds, removed and processed.^39^ Briefly, 1 ml of RHLPSN media was immediately poured into the balloon and transported on wet ice. Within 2 hours of collection, the rectal balloon inner surface was washed with media 5 times to remove any attached secretions and stool. The diluted sample was collected and centrifuged at 16,000 × g for 5 min at 4°C. The clarified supernatant was supplemented with 1X PI1, aliquoted and stored at −80°C for bn-Ab levels. The stool pellet was used for 16S RNA sequencing to assess bacterial diversity.

#### Bacterial DNA extraction of stool pellets, broad-range PCR, and Sequencing

Each stool sample had 500µL of filtered 0.9% saline (30,000 molecular weight cutoff filter, Millipore-Sigma, Burlington, MA) added, and was then vortexed for 30 seconds and stored at −80°C for DNA extraction. DNA was extracted from 125µL rectal sample aliquots using a Qiagen QIAamp BiOstic Bacteremia DNA Isolation Kit (Germantown, MD) and eluted in 120µl of buffer. Negative extraction controls were included for every 20 samples to monitor for reagent contamination. PCR inhibition was monitored using an internal amplification control qPCR assay^40^ and total bacterial DNA was estimated using a broad-range qPCR assay targeting the 16S rRNA gene.^41^ Broad-range PCR targeting the V3-V4 hypervariable region of the 16S rRNA gene was used to generate amplicons from each sample and sequencing was conducted using the Illumina MiSeq platform (Illumina, San Diego, CA) with v3-600 cycle paired end reads (2 × 300) MiSeq Kit..^42,43^ No template PCR controls (sterile water added to the PCR reaction) were included to monitor contamination during PCR amplification and library preparation. An ATCC 20 strain staggered mock community with known composition was used as a positive control (ATCC MSA-1003) to evaluate if bacterial taxa present in the community were detected with our laboratory processes and bioinformatics pipeline.

Raw sequence reads were demultiplexed with the Illumina MiSeq’s onboard software. Demultiplexed reads were processed using *barcodecop* v0.41.^44^ The *DADA2* package was used for processing sequence reads including error correction, dereplication, paired-end assembly, and chimera removal resulting in a list of unique sequence variants (SVs).^45^ A custom reference set of vaginal bacterial sequences^43^ was used to assign taxonomy to individual SVs wherein query sequences were placed on a phylogenetic tree using *pplacer*.^46^ Bacterial taxa with less than 25 reads in a sample were excluded from the sample to minimize contaminant sequences being included in the final dataset. Bacterial sequences judged to be contaminant sequences were removed prior to statistical analyses. All participants receiving a single infusion with stool sample collected at visit 0,2 and 6 weeks post-first infusion (VRC0130mg/kg n=24 and VRC01LS n=9) had successful microbiome sequences to include in the analysis.

#### Rectal Biopsy Collection and Processing

Five rectal biopsies were collected using a radial jaw 4 sigmoidoscopy tool (Boston Scientific). The biopsy for VRC01/VRC01LS levels was placed into an empty tube, flash frozen in dry ice and stored at −80°C. Each frozen rectal biopsy was homogenized in 500μl of ice cold RHLPSN media with 1X PI1, using a homogenizer with a wide saw tooth probe (Omni International).^11^ Rectal homogenates were clarified by centrifugation, aliquoted and stored at −80°C until use.

The biopsy for IHC was embedded in Optimal Cryopreservation Temperature Compound (OCT, Tissue Teck), frozen immediately over an aluminum block surrounded by liquid nitrogen, and stored at −80°C.

Lastly, three biopsies designated for ex vivo HIV challenge were placed immediately into a 2 ml tube containing 1 ml of media containing RPMI-1640 (Gibco) supplemented with L-glutamine (Gibco), antimicrobials (100 U/ml penicillin, 100 µg/ml streptomycin, 0.25 µg/ml amphotericin B [all from Gibco], 0.5 µg/ml Zosyn [Pfizer]) and 10% human AB serum (Gemcell). The biopsies were transported within 60-90 minutes in wet ice to the laboratory for immediate use in HIV-1 challenge assays.

#### Hemoglobin (Hb) ELISA

We used the human Hb ELISA Kit (Immunology Consultants Laboratory [ICL]), according to manufacturer instructions, to measure Hb contamination in processed rectal secretions, and seminal plasma further diluted 1:150 in the provided assay diluent (ICL). All assays were read at 450 nm absorption on a Spectramax i3X Microplate Reader (Molecular Devices). Extrapolation of duplicate samples at multiple dilutions was carried out after 4 parameter logistic (PL) curve fitting in the range of 200 ng/ml to 1.56 ng/ml using Softmax Pro 6.5.1 software. This Hb ELISA kit has minimal cross-reactivity with Hb from animal food sources and is not affected by use of lubricant on OriCol collection devices.^39^

#### Total IgG ELISA

For IgG quantitation we used the human IgG ELISA Kit (ICL) according to manufacturer instructions. We previously demonstrated minimal cross-reactivity in this assay with either animal immunoglobulins potentially present in food, or the lubricant used during collection.^39^ Samples were diluted as follows using the provided diluent: clarified rectal secretions at 1:50; serum at 1:200,000; rectal homogenates at 1:500; clarified seminal plasma at 1:500; with additional dilutions done for samples that were above the upper or lower limits of quantitation (ULOQ and LLOQ). The assays were read at 450 nm absorption on a Spectramax i3X Microplate Reader (Molecular Devices). Extrapolation of duplicate samples at multiple dilutions was carried out using the nCal R package^47^ to fit a 5PL curve in the range of 500 ng/ml to 3.9 ng/ml. See Quantitation and Data QC section for additional details on the LLOQ and ULOQ determinations, data selection, replacement and exclusions.

#### Total Protein Assay

For total protein quantitation, mucosal and serum samples were assayed using Quant-iT Protein Assay Kit (Molecular Probes), according to manufacturer instructions with two additional points to the standard curve (0.375 µg and 0.7 µg) to improve curve fitting. Each additional standard was prepared by mixing pre-defined portions of two of the supplied standards together. All standards were plated at 10 µl per well for a 10-point standard curve. All samples were run using 1.5 µl to minimize the interference of media components (e.g., phenol red) on the assay readout. Processed rectal secretions and tissue homogenates were run undiluted. Processed seminal plasma and sera were diluted at 1:30 and 1:80, respectively, with RPMI-1640 (Gibco). Additional dilutions were performed for mucosal specimens if the primary dilutions fell outside the limits of quantitation. The assay was read by monitoring fluorescence (470 nm excitation, 570 nm emission) on a Spectramax i3X Microplate Reader (Molecular Devices). Extrapolation of duplicate samples was carried out using the nCal R package to fit a 5PL curve in the range of 5 µg to 0.25 µg; a quality control threshold of <21% CV for the duplicates was applied.

#### VRC01 and VRC01LS Quantitation

Study products were measured in serum and mucosal samples from all timepoints using a customized, high-sensitivity Erenna immunoassay with specific detection by 5C9.^48^ The assay is well correlated with validated ELISA.^11^ Paramagnetic microparticle beads (MPs) were conjugated to mouse 5C9-IgG2a using the Singulex capture labeling kit (Millipore cat# 03-0077-02) at a concentration of 12.5μg of antibody per mg of MPs according to the manufacturer’s instructions. Mouse anti-human IgG1 (Invitrogen cat# MH1015, Clone HP6070) was conjugated to Alexa647 using the Singulex detection labeling kit (Millipore cat# 03-0076-02) according to the manufacturer’s instructions. All buffers to perform the assay were provided in the Singulex Immunoassay development kit (Millipore cat# 03-0078-00). Serial dilutions of the clinical lot of VRC01 (J. Mascola lab, NIAID Vaccine Research Center; 100,000 pg/ml to 29 pg/ml) in 1× Singulex Discovery Standard Diluent were used to generate the standard curve. Study samples were diluted in the same standard diluent as follows: 1:1000-1:10,000 (serum), 1:10-1:100 (seminal plasma and rectal tissue lysates), 1:10 (rectal secretions) and filtered through 96-well Filter Plates (Pall). Additional dilutions were performed for mucosal specimens if the primary dilutions fell outside the limits of quantitation. Standards and samples were loaded into assay plates (100μl/well) and incubated with freshly prepared 50 μg/ml 5C9 IgG2a MPs at (100μl/well) for 2 hours at 25°C with agitation on a Jitterbug Microplate Incubator Shaker (Boekel Scientific) at shake speed 5. Following incubation, the assay plates were washed using 1× wash buffer on a Hydroflex 96-well microplate washer (Tecan) and a plate magnet to hold MPs in place during wash steps. Labeled detection reagent was added at 500 ng/ml (20μl/well) in Discovery Assay Buffer and incubated for 1 hour at 25 °C with agitation. After several rounds of washing, MPs were transferred to fresh assay plates in 200-300 μl volumes of 1× wash buffer. Buffer aspiration was performed using the plate washer in conjunction with the magnetic plate holder to keep MPs in place. Immune complexes were released from MPs by incubation with acidic elution buffer B (11μl/well) for 10 min at 25°C with agitation. The eluates were subsequently neutralized by transferring 10μl of each sample into a 384-well assay plate containing 10μl/well of neutralization buffer D. The 384-well plate was then heat sealed using microfoil seals and ALPS 50 V Microplate Heat Sealer (Fisher Scientific). Samples were then read on the Singulex Erenna instrument according to manufacturer instructions. VRC01/VRC01LS concentrations in diluted study samples were extrapolated from 5PL standard curves using the event photon raw data fitted with Bayesian modeling. Prior information for the Bayesian model was the curve-to-curve variability, and the Markov Chain Monte Carlo (MCMC) settings were optimized based on simulation experiments and real data examples. All study samples and standard curve were run in triplicate.

#### Quality Control and Quantitation for IgG, Total Protein and VRC01/VRC01LS Levels

Exclusions for failed quality control were pre-established. Secretions with concentrations of free Hb above 10,000 ng/ml were excluded from analysis as they contained more than 10% blood serum contamination. Additionally, all samples above the plate-specific maximum upper limit, (ULomax, the larger value of the upper limit of detection [ULOD] and ULOQ), or both below the %CV threshold (%CV of signals ≤20% for IgG and VRC01/VRC01LS levels, %CV of estimated concentration ≤21% for protein levels) and above the plate-specific minimum lower limit (LLomin, the smaller value of lower limit of detection [LLOD] and LLOQ) are excluded from analysis and rerun at dilutions that supported quantitation. If no sample was available for additional reruns, the sample was reported as failing QC, as its result was not quantitative.

When data were available from multiple runs and/or dilutions, among samples above the plate-specific LLOQ and below the %CV threshold (%CV of signals ≤20% for IgG and VRC01/VRC01LS levels, %CV of estimated concentration ≤21% for protein levels), estimated concentration levels with the smallest standard error were used for downstream analyses. If multiple results had the same standard error, the geometric mean of those tied results was reported. For total IgG levels and total protein levels, if all the runs for that sample were below the LLomin, or a sample had a result above the LLomin but its %CV was greater than the threshold (%CV of signals for IgG levels >20%, %CV of estimated concentration for protein levels > 21), and the rerun of this sample and all the other runs were all valid (%CV not above the threshold, estimated concentration above the LLomin) except for being below the LLomin, the run with the smallest dilution factor (DF) was selected. If there were multiple records with the same DF for the study sample, to be conservative, the one with larger LLomin was selected and the value was replaced by half of the dilution-adjusted LLomin determined in each run.

For VRC01/VRC01LS levels, all standard curve dilutions used for extrapolation had a recovery in the range of 80-120%. If all the runs for that sample were below the LLomin, or a sample had a result above the LLomin but its %CV of signals was greater than the threshold, 21%, and the rerun of this sample and all the other runs were all valid (%CV not above the threshold) except for being below the LLomin, the run with the smallest dilution factor (DF) was selected. If there were multiple records with the same DF for the study sample, to be conservative, the one with larger LLomin was selected and the value was replaced by half of the dilution adjusted LLomin determined in each run.

For Figure 3 and 4, measurements at baseline included all participants who donated rectal randomized to VRC01 groups excluding samples that failed pre-specified assay QC (such as insufficient sample for measurement or hemoglobin contamination). Figure 3 and 4 graphs with samples collected after the third infusion additionally exclude 7 individuals who did not receive the last VRC01 infusion (Figure 1; 4 terminations, 1 product discontinuation and 2 missed infusions). For Figure 5, measurements at baseline included all participants who donated rectal and received either VRC01 or VRC01LS, excluding samples failing pre-specified assay QC (such as insufficient sample for measurement or hemoglobin contamination). Figure 5A includes 4 early terminations, 2 product discontinuations, and 3 participants who missed their last VRC01/VRC01LS infusion (open symbols); these are excluded from Figures 5B and 5C.

**Figure 3.**
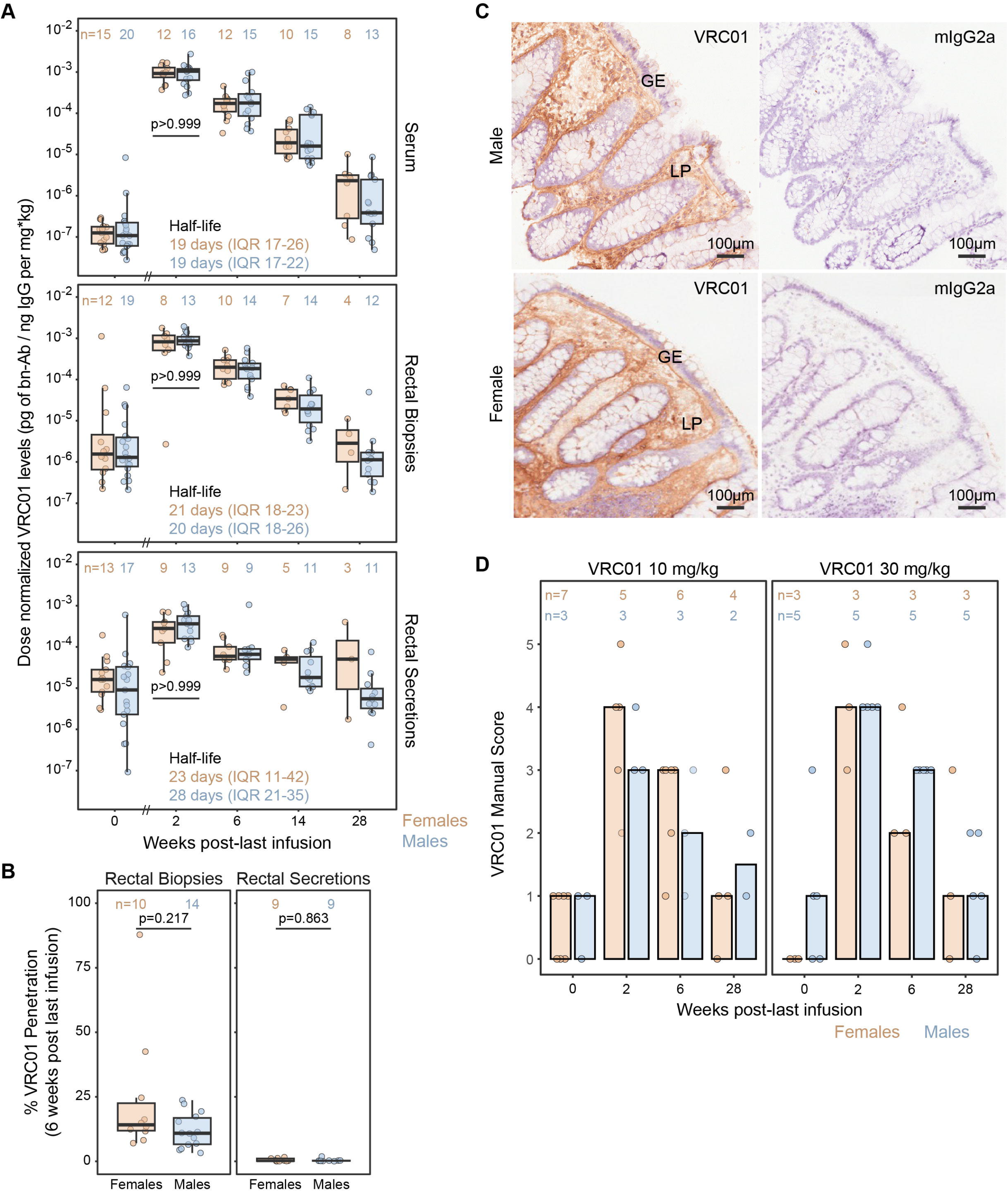
Comparisons of VRC01 PK by sex. Dose normalization was used to combine data from all participants who donated rectal samples and received the last infusion among VRC01 10mg/kg ×4 and 30mg/kg ×4 groups (males, light blue; females, light orange). Analysis includes specimens collected at 0 (baseline), 2, 6, 14, and 28 weeks post-last infusion. A) Dose and IgG normalized VRC01 levels. The VRC01 Cmax for both sexes was compared in serum (top panel), rectal biopsies (middle panel) and rectal secretions (bottom panel) using Wilcoxon test after Holm-Bonferroni adjustment. Median half-life and interquartile range (IQR) are depicted for each sex. B) Protein normalized VRC01 mucosal penetration (as percent of serum levels). Penetration among sexes in rectal biopsies (left panel) and secretions (right panel) was compared at 6 weeks post-last infusion to allow equilibrium between mucosa and serum (Wilcoxon test after Holm-Bonferroni adjustment). C) VRC01 localization in rectal biopsies by sex. Representative rectal tissue images of males (top panels) and females (bottom panels) collected at Cmax for two participants in the VRC01 10mg/kg ×4 arm. OCT embedded rectal biopsies were stained with 5C9 (VRC01 idiotype, left panels; DAB brown color stain) or mouse IgG2a (isotype control, right panels; DAB brown color stain). Hematoxylin (blue stain) was used to counter stain. GE indicates glandular epithelium; LP stands for lamina propria. D) Manual scoring of stain intensity in IHC images from rectal biopsies. Manual score has a 0-5 discrete scale, with maximal staining at 5, and minimal at 0. In the graph the score of mIgG2a stain (isotype control) was subtracted from that of 5C9 for each rectal biopsy. Dots are individual scores and bars mark the median. Since dose-adjustment is not recommended for discrete scores, VRC01 10mg/kg (left panel) and 30mg/kg (right panel) are shown separately. N denotes the number of samples measured at each timepoint for each sex and dose group.

**Figure 4.**
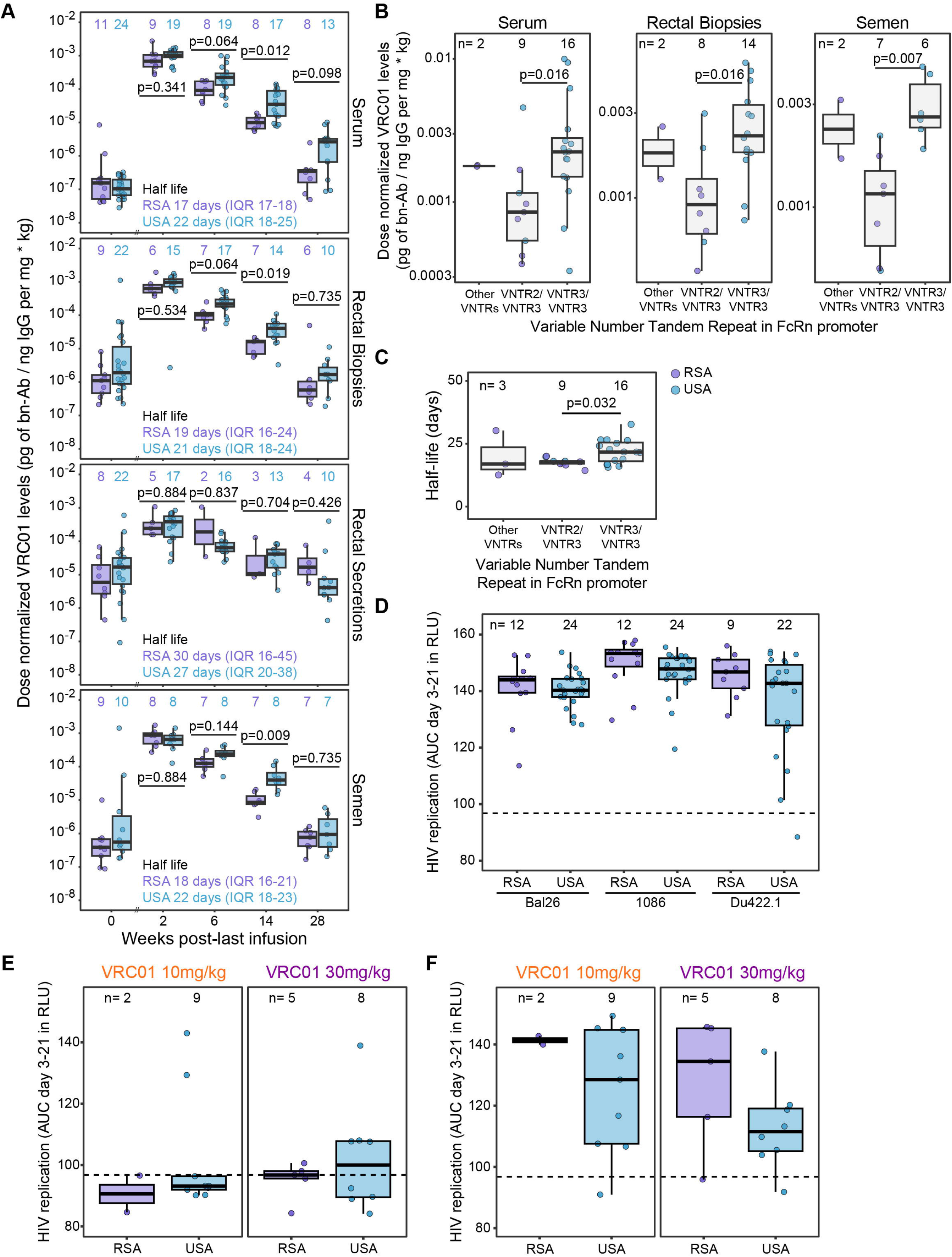
Comparisons of VRC01 PK, FcRn genetics and ex-vivo protection among participants from two geographic regions. A) Dose and IgG normalized VRC01 levels examined in RSA (purple) and USA (blue) participants from both VRC01 groups at 2-28 weeks post-last infusion. Serum (top panel), rectal biopsies (second panel from the top), rectal secretions (third panel from the top) and semen (bottom panel) were assessed. P-values are Wilcoxon tests adjusted for multiple comparisons and timepoint. Half-lives (median and IQR) are colored for each geographic region. Time point 0 denotes baseline VNTR3 (pre-infusions). Numerals at the top of each panel are the number of samples (A-D). B) Dose and IgG normalized VRC01 levels separated by the VNTRs at both FcRn alleles. C) VRC01 half-life separated by the VNTRs at both FcRn alleles. For B and C, participants from RSA(purple) had VNTR2/VNTR2 (n=1), VNTR2/VNTR4 or 5 (n=1) and VNTR2/VNTR3 (n=6) genotypes. Participants from USA (blue) had VNTR3/VNTR3 (n=14) and VNTR2/VNTR3 genotypes (n=3). D) Ex-vivo HIV infection of rectal biopsy explants from two geographic locations at baseline, prior to VRC01 infusion. All participants donating rectal samples, regardless of treatment group assignment, were included, as this collection occurred previous to any infusion. To assess HIV-1 infections representative of the two geographic locations, biopsy explants from both locations were challenged with replication-competent HIV-1 viruses expressing nanoluciferase and Bal26 (clade B), 1086 (clade C) or Du422.1 (clade C) envelopes. HIV-1 infection was monitored by luminescence of secreted nanoluciferase. Dashed line indicates background luminescence of explants treated with antiretrovirals, indicating no viral replication. VanElteren p=0.012. E and F) Ex-vivo infection of rectal biopsy explants from two geographic locations at E) Cmax and F) 6 weeks post-last infusion. To assess the functionality of VRC01 infusions in participants from both regions, biopsy explants from RSA (purple) and USA (blue) were challenged ex vivo with HIV-1_Bal26_ (VRC01 IC80=0.016μg/ml). Rectal samples were from VRC01 10mg/kg ×4 (orange heading, left panel) or 30mg/kg ×4 (purple heading, right panel) recipients who received the last infusion. Dashed line indicates background luminescence of explants treated with antiretrovirals, indicating no viral replication.

**Figure 5.**
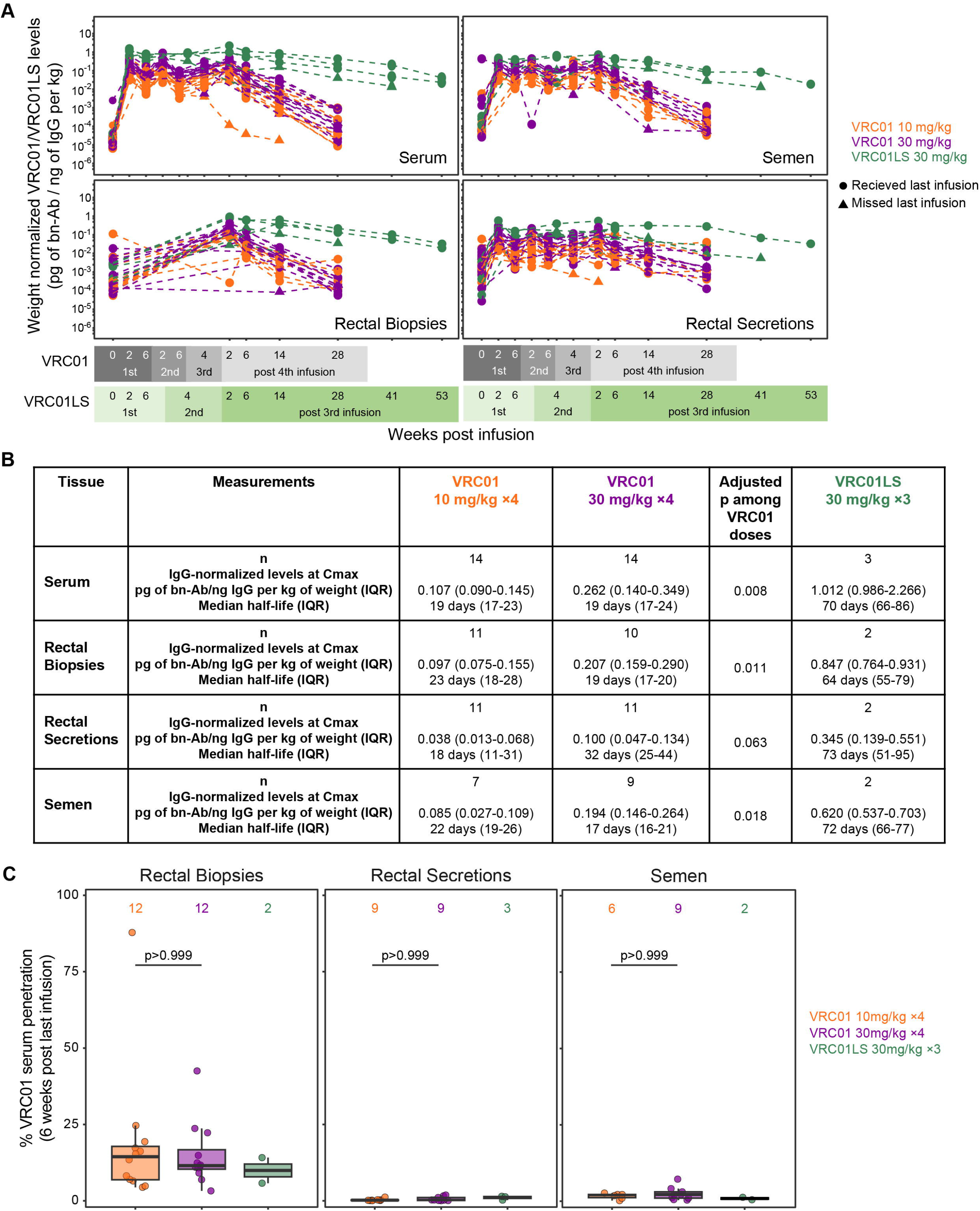
Comparisons of bn-Ab PK among the different infusion groups. A) Pharmacokinetics of weight and IgG-normalized bn-Ab levels examined at baseline (week 0) and 2-53 weeks post infusion. bn-Ab levels from participants receiving VRC01 10mg/kg ×4 (orange), VRC01 30mg/kg ×4 (purple) and VRC01LS 30mg/kg ×3 (green) were analyzed in serum (top left panel), rectal biopsies (bottom left panel), rectal secretions (bottom right panel) and semen (top right panel). X-axis shows timepoints after each of four VRC01 infusions (each depicted in a different gray shade) and after each of three VRC01LS infusions (each depicted in a different green shade). Participants who received the last infusion are depicted by circles. Those who missed the last infusion are depicted by triangles (n=3). For rectal biopsies, an artificial line connects baseline to the final infusion timepoints, because no biopsies were collected after earlier infusions. B) Comparisons of Cmax (2 weeks post-last infusion) and median half-life among treatment groups in the different compartments. The n indicates the number of participants compared. Adjusted Wilcoxon p-value compares VRC01 10mg/kg ×4 (orange) and 30mg/kg ×4 (purple) groups. There were insufficient participants in the VRC01LS 30mg/kg ×3 group (green) to conduct statistical comparisons. C) Protein normalized bn-Ab mucosal penetration is shown as a % of serum among the treatment groups. Penetration in rectal biopsies (left panel) and rectal secretions (middle panel) and semen (right panel) was compared among VRC01 10mg/kg ×4 (orange), VRC01 30mg/kg ×4 (purple) and VRC01LS 30mg/kg ×3 (green) at 6 weeks post-last infusion (to allow equilibrium between mucosa and serum). P-values are Wilcoxon tests adjusted for multiple comparisons.

#### Localization of VRC01 and VRC01LS by Immunohistochemistry

OCT-embedded blocks were sectioned in a cryostat at 5 µm thickness and placed on Bond Apex slides (Leica). Slides were air-dried for 30 minutes and stored at −80°C until staining.

Two consecutive sections from each block were fixed in cold acetone for 20 minutes at −20°C and air dried for 1 hour, after which staining was conducted in the Leica Bond Autostainer (Leica). The slides went through a 5 minute 0.3% hydrogen peroxide incubation to remove endogenous peroxidases. After washing with Leica Bond Wash, the slides were incubated for 10 minutes in protein block (0.05M Tris [Fisher], 0.15M NaCl [Fisher], 0.25% Casein [MP Biomedicals], 0.1% Tween [Sigma] and 10% human serum [Jackson Immunoresearch]) followed by Leica Bond wash. One slide was incubated for 30 minutes with 1 μg/ml 5C9 (J. Mascola lab) and the other with 1μg/ml mouse IgG2a isotype control (R&D Systems cat# MAB003, clone 20102) diluted in high salt antibody diluent (Leica). Then the sections were washed for three 2-minute washes with Leica Bond Wash, followed by a 12-minute incubation with Leica Power Vision anti-mouse IgG HRP (Leica Cat# DPVM-110HRP). After 3 Leica bond washes, the antibody staining was developed for 10 minutes with mixed 3,3′-Diaminobenzidine (DAB) Refine (Leica), followed by washes with deionized water and a 4-minute counterstain with hematoxylin. After staining, the slides were dehydrated with ethanol and xylene, and coverslipped (Cytoseal XYL).

Stained sections were imaged using a semi-automated digital pathology TissueFAXS system (Tissuegnostics GmbH) containing a Zeiss Imager Z2 upright microscope (Carl Zeiss Microscopy) with an 8-slide motorized stage (Marzhauser Wetzlar GmbH). A Plan Apochromat 20×/0.8 objective was used to take individual images, and composite images for the entire section were compressed 50%. The images had a pixel resolution of 0.276 μm/pixel and a bit depth of 8 (3 channels).

Manual scoring of the intensity of the rectal lamina propria was conducted by visually inspecting and scoring the intensity of DAB with discrete numbers ranging 0-5, blinded to group assignment, participant and visit number. No body weight adjustment was applied to this measurement to preserve the discrete characteristics of the manual score. In Figure 3D, 2 participants missing the fourth infusion were excluded, 1 due to product discontinuation and 1 due to damage to the biopsies during shipment/storage.

#### Viruses

For explant HIV-1 challenges, we titered and used secreted NanoLuc® (sNLuc)-expressing, replication-competent HIV-1 proviruses (designated pNL-sNLuc.T2A) in which the ectodomain of gp160/Env is encoded by different heterologous strain *env* sequences Bal26, 1086 and Du422.1,^12^ which were derived from a chronic Clade B isolate^49^ and two early/acute Clade C isolates,^50^ respectively.

#### In Vitro IC80 Neutralization

The neutralization capacity of the clinical stocks of VRC01 and VRC01LS against these viruses was measured in a validated assay,^51,52^ after a single round of infection in TZM-bl cells. A pre-titrated dose of virus was incubated with serial 3-fold dilutions of the bn-Abs in duplicate in a total volume of 150µl for 1 hour at 37°C in 96-well flat-bottom culture plates. Freshly trypsinized cells (10,000 cells in 100µl of growth medium containing 75µg/ml DEAE dextran) were added to each well. One set of control wells received cells + virus (virus control) and another set received cells only (background control). After 48 hours of incubation, 100µl of cells was transferred to a 96-well black solid plate (Costar) for measurements of luminescence using the Britelite Luminescence Reporter Gene Assay System (PerkinElmer Life Sciences). Neutralization titers are the concentration of VRC01 at which relative luminescence units (RLU) were reduced by 50% (IC50) or 80% (IC80) relative to virus control wells after subtraction of background RLUs in cell control wells. Pharmaceutical grade VRC01 and VRC01LS were assayed against each virus three times at multiple concentrations starting with 100 μg/ml. PVO.4, a clade B virus with an IC80 of ∼1 μg/ml to VRC01, was included in each assay as a positive control.

#### Ex vivo HIV-1 challenge of rectal explants

HIV-1 challenge assays were conducted blinded to group categorization. Each biopsy was sectioned into 2 mm explants (∼2-3 per biopsy), which were evenly distributed along with the transport media into infection tubes (with 3 explants per tube per challenge virus). Within 60-90 minutes of biopsy collection, rectal pieces were challenged for 2 hours at 37°C with either 1 million infectious particles of HIV-1_Bal26_, 3 million infectious particles of HIV-1_1086_, or 3 million infectious particles of HIV-1_Du422.1_. The virus inoculum for each strain was determined empirically by the dose of virus leading to infection in 90% of healthy rectal tissue, not incubated with broadly neutralizing antibodies.

A portion of the viral inoculum was saved for downstream analyses prior to washing the explants 10 times using 500 μl exchanges of PBS in the infection tubes. The explants were then weighed by difference with the empty tube, transferred to individual transwell inserts (Corning) containing Surgifoam supports (Ethicon), placed in a 24-well plate (Corning) containing 1.1ml of growth medium [(RPMI-1640 (Gibco) supplemented with L-glutamine (Gibco), 100 U/ml penicillin, 100 µg/ml streptomycin, 0.25 µg/ml amphotericin B (all from Gibco) and 0.5 µg/ml Zosyn (Pfizer), 10% human AB serum (Gemcell) and 50 IU/ml IL-2 (Peprotech)] and activated for 48 hours with 0.5 µg/ml pre-titrated PHA (REMEL). Thereafter, media was collected and replenished with growth media every 3 days for the duration of the 20 day culture.

To monitor HIV-1 infection, the sNLuc activity in 20 µl of conditioned explant culture media was measured using the Nano-Glo® Luciferase Assay System (Promega).^12^ The relative light unit (RLU) values were scaled by culture volume [RLU × culture volume (ml)/ Nano-Glo® assay volume (ml)] and plotted for each collection time point to visualize HIV-1 production over time. To quantify overall virus replication, log area under the curve (AUC) from Days 2-20 post-infection was calculated using the trapezoidal rule in R version 4.0.4. Lack of HIV replication was defined by the AUC of viral challenges in in the presence of antiretrovirals. We demonstrated that 10 different nanoluc assays for quantitation of HIV replication provided concordant readings in the SEA and CPT laboratories, as these experiments were carried out with identical reagents and techniques, but in the locations where the tissue was collected and immediately assayed to prevent the bn-Abs from leaking out of the tissue (Figure S3D). This indicated that the ex-vivo HIV replication could be compared and combined regardless of the assay site.

Modified Kaplan-Meier Curves were generated based on explant challenges collected and challenged at different timepoints after the last infusion received. Protection for each individual was defined as no HIV replication in all challenged explants from an individual timepoint. Loss of protection was indicated by one or more biopsies showing HIV-1 replication.

Comparisons in Figures 4D included all available data from all groups. Figures 4E and 4F excluded 2 participants who missed the last infusion and 1 VRC01 product discontinuation. Figure 6 included participants not receiving the full infusion regimen.

**Figure 6.**
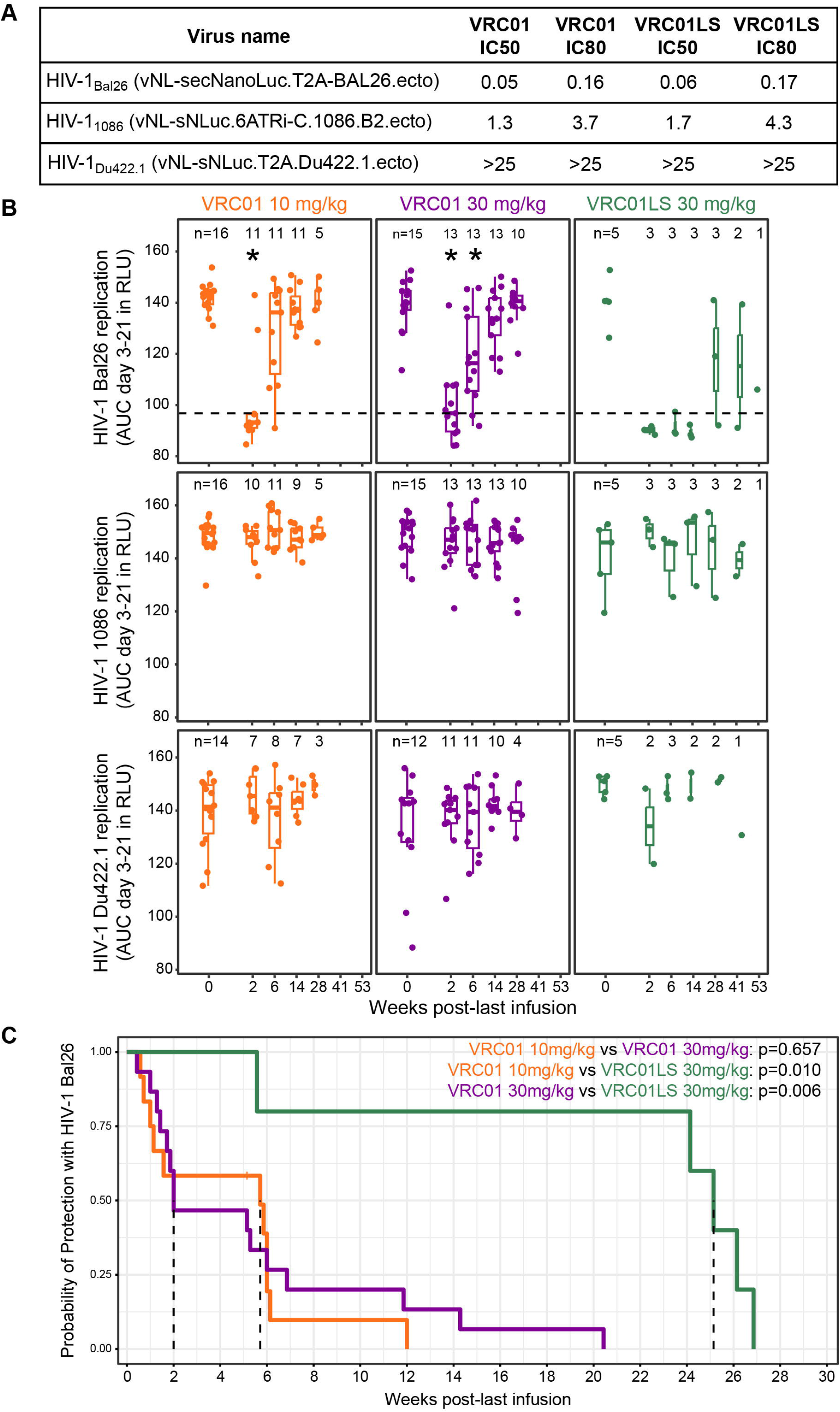
Comparisons of bn-Ab functionality in ex-vivo explant challenges among treatment groups. A) VRC01/LS neutralization sensitivities of sNLuc HIV-1 reporter viruses used for *ex vivo* challenge assay and measured in a validated TZM-bl neutralization assay. Inhibitory Concentrations (IC in µg/ml) at which relative luminescence units (RLUs) were reduced 50% or 80% compared to virus control wells (no bn-Ab sample). Values for HIV-1_Bal26_ and HIV-1_1086_ are considered positive for neutralizing activity based on the criterion of >3X the observed background. B) Protection from ex-vivo viral challenge after multiple infusions. Rectal biopsies were collected from study participants at baseline (week 0) and 2, 6, 14, 28 and 53 weeks after the last scheduled infusion. The n at top of each timepoint indicates the number of participants. Rectal biopsies collected from VRC01 10mg/kg ×4 (orange, left panels), VRC01 30mg/kg ×4 (purple, center panels) and VRC01LS 30mg/kg ×3 (green; right panels) recipients were challenged with three viruses with distinct susceptibility to VRC01/VRC01LS neutralization: highly sensitive HIV-1_Bal26_ (top row), moderately sensitive HIV-1_1086_ (middle row) and resistant HIV-1_Du422.1_ (bottom row). Stars indicate significant protection differences (p<0.05) compared to baseline. Dashed line indicates background luminescence of explants treated with antiretrovirals, indicating no viral replication with HIV-1_Bal26_. C) Modified Kaplan-Meier curves for rectal explant protection from replication competent HIV-1_Bal26_ in ex-vivo explant challenges conducted with biopsies collected after the last bn-Ab infusion for the 3 treatment groups: VRC01 10mg/kg ×4 (orange; n=12), VRC01 30mg/kg ×4 (purple; n=15) and VRC01LS 30mg/kg ×3 (green; n=5). Probability of protection for the participants is defined by having no HIV-1 replication after ex-vivo challenge of three explant replicates from a single post-infusion timepoint. Analysis included participants who did not receive the final infusion, and the time after infusion was calculated based on the last received infusion. P-value is Kaplan-Meier log rank; inter-group comparisons are depicted in the top right of the graph.

### QUANTIFICATION AND STATISTICAL ANALYSIS

#### Statistical Analysis

In each figure and table, n indicates the number of participants included to compute summary measures or calculate differences. All safety analyses were performed using SAS (version 9.4; SAS Institute, Cary, North Carolina), and other analyses using R (Version 4.0.4 or 4.2.1).^47^ Statistical significance was determined at p<0.05.

VRC01/VRC01LS levels, total IgG and total protein levels in serum and mucosal samples were calibrated via the standard curve on each assay plate. A five-parameter logistic (5PL) model was used to fit the standard curve data via the nCal package (Version 2021.11-30) in R (Version 4.0.4).^47^ To account for heterogeneity in the size and absolute concentration (e.g., rectal secretions flushed with media during collection) of the samples (e.g., biopsies), IgG- and protein-normalizations were performed by dividing VRC01/VRC01LS levels (pg/ml) by the total IgG or protein levels (ng/ml). To account for heterogeneity in total dose amount received, these relative concentrations were further normalized by the body weight of each participant for between group comparisons. All secretion samples deemed Hb contaminated or with insufficient sample for quantitation were excluded from analysis.

The percent penetration into different mucosal compartments was calculated as the VRC01/VRC01LS levels in each of the mucosal specimen type divided by those in serum multiplied by 100. Percent penetration was not normalized to weight or dose, since the values would be cancelled when dividing the mucosal value by the one of serum in the same participant. For the calculation of percent penetration for a given specimen type, baseline level for participants with missing baseline samples were imputed using the approach described below; post-baseline levels below the imputed (if not observed) or observed baseline level were truncated at the baseline level before the percent penetration calculation. As to baseline imputation, levels in biopsy samples were imputed using the 95^th^ percentile of the combined Group 1-3 baseline level for the same specimen type. Levels in serum and secretion samples for participants who missed the pre-infusion sample collection were conservatively imputed using the 95^th^ percentile of the available baseline level data from the rest of the participants.

Participants excluded from the assays are described in the methods for each assay type. A total of 11 females enrolled in the study did not donate rectal tissues; so they are included in the safety data, but are not included in figures 2-6. Wilcoxon rank sum tests were used to compare outcomes between groups and 2-sided p-values are calculated. The Holm-Bonferroni method was used to adjust for multiple comparisons in the analysis of each endpoint. The log-linear portion of the concentration-time curves were used to calculate the elimination half-life estimates using log(2) divided by the slope of a linear regression line of the points from Cmax. In the elimination half-life calculations, only data collected ≥10 days after infusion were included until the last visit or until the visit where more than half of the samples were below the 95^th^ percentile of the baseline level, whichever came first.

Exploratory analyses were conducted to assess the impact of administering either VRC01 or VRC01-LS on the diversity of the gut microbiome among participants from RSA and the USA in R (version 4.2.1). The Shannon index was used to measure stool bacterial richness and evenness in stool samples,^53^ where higher values indicate greater alpha diversity. To determine whether these indices changed over time, we used a linear mixed-effects model, adjusting for study week (time), country (RSA vs. USA), and treatment (VRC01 vs. VRC01-LS) as fixed effects with a random intercept. The analysis also considered potential interactions between time and treatment. As a measure of differences in bacterial community profiles between groups, we used the Bhattacharyya coefficient;^54^ the significance of differences of this beta diversity measure across countries and treatments was evaluated using permutational analysis of variance (PERMANOVA). Additionally, dimensionality reduction through *t*-distributed stochastic neighbor embedding (*t*-SNE) was performed to visualize microbial distributions across study visits. Using EdgeR, we compared the relative abundance of each bacterial species between RSA and USA, for each study week separately, to identify the species found in one of the two different geographic regions.

## Results

### Study Conduct

HVTN 116 was a phase 1 open-label trial (Clinicaltrials.gov NCT02797171) designed in two parts (single and multiple intravenous bn-Ab infusions) with independent randomization and distinct objectives. The first part evaluated VRC01 and VRC01LS biodistribution and function in participants from the USA after a single infusion (Groups 4, 5).^11^ This report describes the longitudinal results of three multiple infusion groups (Figure 1). Group 1 received 4 infusions of 10mg/kg VRC01, once every two months (10mg/kg VRC01 ×4); Group 2, received 4 infusions of 30mg/kg VRC01, once every two months (30mg/kg VRC01 ×4); and Group 3, received 3 infusions of 30mg/kg VRC01LS, once every three months (30mg/kg VRC01LS ×3).

Groups 1-3 enrolled 53 healthy adult volunteers without HIV: 12 males and 16 females in Seattle, USA; and 12 males and 13 females in Cape Town, RSA). Most participants received their scheduled infusions (Figure 1), with 86% retention at the last study visit. The median follow-up time for 10mg/kg VRC01 ×4 and 30mg/kg VRC01 ×4 recipients was 49 weeks (range 1-53 weeks), and for 30mg/kg VRC01LS ×3 recipients was 49 weeks (range 36-76 weeks). The median time of follow-up after the last bn-Ab infusion was 27 weeks in VRC01 Groups 1 and 2 and 39 weeks in VRC01LS group 3.

Blood and mucosal samples were collected at multiple visits (Figure 1). Males donated semen, rectal biopsies and rectal secretions. In SEA, females donated cervical, vaginal and rectal biopsies, in addition to rectal and cervicovaginal secretions. In CPT, for logistical reasons, females donated cervical, vaginal and cervicovaginal secretions, but could switch to donate rectal biopsies and rectal secretions, if not amenable to genital tract sampling. Therefore, the trial collected samples from the intestinal compartments in participants of both sexes in two geographic locations (Table S1). The participants had similar age ranges, but due to differences in body weight among males and females (Table S1), comparisons are normalized by body weight to account for the body weight-based dosing of the bn-Abs.

### Safety and Reactogenicity

Infusions were well tolerated, and no severe or potentially life-threatening solicited Adverse Events (AEs) occurred (Figure S1). Participants mostly reported mild solicited local and systemic symptoms. At the site of infusion, one participant receiving VRC01 10mg/kg had moderate erythema (5cm-10cm diameter); one participant receiving VRC01 30mg/kg had moderate tenderness. Solicited systemic symptoms for VRC01 recipients (10mg/kg and 30mg/kg, respectively) included moderate fatigue (n=2 and 2), headache (n=1 and 2), chills (n=1 and 0), and diarrhea (n=1 and 0). One VRC01LS recipient reported moderate nausea.

Two participants reported infusion-related reactions (IRRs). One VRC01 10mg/kg participant experienced a moderate IRR after the second infusion, with lightheadedness and chest discomfort. The IRR started one minute after the infusion began and continued for 56 minutes. They were treated with intravenous fluids and oral antihistamine, and symptoms resolved without any sequelae. One 30mg/kg VRC01LS recipient reported severe acute allergic urticaria that started 3 days post-first infusion and completely resolved without treatment 6 days later. The study product administration was discontinued for both participants (Figure 1).

Tier 1, 2 and 3 anti-drug antibodies (ADA) were measured in all participants at baseline and in all available samples 28 weeks after final infusion. Three participants of 53 (6%) tested positive for all three tiers of ADA at baseline, but none tested positive 28 weeks after final infusion, indicating that the infusions did not induce ADA. The three participants who tested positive at baseline had no safety issues during bn-Ab administration.

### Microbiome diversity and composition before and after bn-Ab infusions

As we had previously demonstrated that VRC01 and VRC01LS reaches the rectal compartment after a single infusion,^11,12^ we explored the possibility that bn-Ab infusions could cause microbiome alterations. Stool samples from participants receiving 30mg/kg of VRC01 or VRC01LS were obtained at baseline, and 2 and 6 weeks post-first infusion, as bn-Ab is detectable in the rectal compartment at these timepoints^11,12^ and the highest amount of bn-Ab was most likely to show an effect. Samples from 7 South African participants and 26 USA participants (12 from the single infusion groups recruited in Philadelphia and Cleveland^11^ and 14 from Seattle enrolled in the multiple infusion groups described here) were included in the analysis of microbial diversity. We examined sequences from the V3-V4 region of the 16S rRNA gene and studied the bacterial genomes. We observed no changes in alpha diversity (Shannon’s index; Figure 2A) or beta diversity (Battacharyya coefficient; Figure 2B), between pre- and post-first infusion timepoints among VRC01 and VRC01LS recipients. A *t*-distributed stochastic neighbor embedding (*t*-SNE) analysis of bacterial composition also confirmed no changes over time (Figure 2C). This indicated that a single 30mg/kg infusion of VRC01 or VRC01LS in adults did not cause intestinal microbiome modifications.

However, when we assessed regional differences, the microbiome composition of USA and South African participants clustered separately (Figure 2D; permanova p=0.001), An EdgeR analysis identified 9 bacterial genera/species as significantly differentially represented at Week 0, 2 and 6 after adjusting for multiple comparisons to control the false discovery rate (FDR) to 5%. Four genera were more abundant in RSA than in the USA: *Prevotella* (Figure 2E), *Prevotellamassilia* (Figure 2E)*, Dialister,* and *Intestinimonas*, One species, *Phascolarctobacterium succinatutens,* was more abundant in RSA, whereas four species were significantly more abundant in the USA: *Dysosmobacter welbionis* (Figure 2F)*, Bacteroides koreensis/ovatus* (Figure 2F), *Ruminococcus torques* and *Mediterraneibacter gnavus*. Despite the regional differences, there were no significant changes after bn-Ab infusion in either region (Figure 2D, 2E, 2F).

### Rectal VRC01 distribution in females and males

To assess potential differences in VRC01 PK among males and females, we examined VRC01 levels in serum, rectal biopsies and rectal secretions, after four infusions. VRC01LS could not be assessed for differences between sex due to insufficient sample size. VRC01 concentrations in each compartment were measured by Singulex^12,48^ and normalized to total IgG and bn-Ab dose to account for dilutions of mucosal sample processing, to compare the bn-Ab levels to endogenous IgG, and to include both 10mg/kg and 30mg/kg VRC01 ×4 recipients in the comparisons.

In serum and rectal compartments, no differences in VRC01 levels were observed at Cmax (maximal concentration; 2 weeks post last infusion) or in bn-Ab half-life among females and males who received their fourth infusion (Figure 3A). We also assessed the penetration of VRC01 into rectal tissue and secretions, by normalizing VRC01 concentrations to total protein, and expressing them as a percent of serum VRC01 levels. No differences in VRC01 penetration were observed in rectal biopsies or rectal secretions (Figure 3B). An examination by immunohistochemistry (IHC) also demonstrated similar localization of VRC01 in the rectal lamina propria and selected glandular epithelial cells (Figure 3C), and no apparent differences in the manual scoring of VRC01 staining (Figure 3D). Given these similarities, we combined data from females and males to analyze geographic differences and among treatment groups.

### Rectal VRC01 distribution in participants from two geographic regions

To evaluate VRC01 levels among participants from two different regions, we examined dose- and IgG-concentration-normalized serum, rectal biopsies, rectal secretions, and semen after four infusions of VRC01. VRC01LS could not be assessed due to the small sample size.

Total IgG levels used for normalization in serum (p=0.004) and rectal biopsies (p=0.004) from CPT participants were higher at all timepoints compared to those of SEA participants (Figure S2A). However, no geographic differences in VRC01 levels at Cmax were observed in serum, rectal compartments, or semen among participants who received the fourth infusion (Figure 4A), suggesting this was not the product of differential normalization, which should occur at all timepoints.

Instead, VRC01 levels at 6 weeks post-last infusion trended higher in SEA vs. CPT participants in serum (p=0.064) and rectal biopsies (p=0.064; Figure 4A). At 14 weeks post-last infusion, VRC01 levels were higher among SEA vs. CPT participants in serum (p=0.012), rectal biopsies (p=0.019) and semen (p=0.009). At week 28 post-last infusion, the same trend was seen in serum (p=0.098) but not for mucosa, which had returned to baseline levels. The differences observed were not due to differences in the days of sample collection among the SEA and CPT participants, indicating this was not artifact of earlier collections in SEA (Figure S2B). Consistent with the results, median VRC01 half-life in serum, rectal biopsies and semen was slightly higher in SEA participants than in CPT participants (Figure 4A).

The differences in VRC01 and total IgG prompted us to examine FcRn promoter polymorphisms, as the Variable Number Tandem Repeat (VNTR) affects FcRn transcription and protein levels.^55^ Individuals who are VNTR3/VNTR3 homozygotes have improved recycling of other monoclonal antibody therapies, with higher antibody levels.^56–58^ Most SEA participants were VNTR3 homozygous (83%), and those individuals had increased VRC01 at week 6 post-last infusion in serum (p=0.016), rectal biopsies (p=0.016) and semen (p=0.007; Figure 4B) and longer serum half-lives (p=0.032; Figure 4C). In contrast, most CPT participants were heterozygous for VNTR2/VNTR3 (66.7%), and heterozygotes had lower VRC01 levels at week 14 (Figure 4B), and shorter VRC01 half-lives (Figure 4C). Thus, the VNTRs in the FcRn promoter could potentially explain some of the geographic differences observed.

We wanted to examine potential geographic differences in the susceptibility of rectal explants to ex-vivo HIV-1 challenges. Since the assay was performed on fresh tissue, within hours of collection to prevent leaking of the bn-Abs, we first demonstrated that the HIV replication measurements conducted in SEA and CPT labs were concordant and could not explain geographic differences in challenges with 3 viruses containing different Envs (1086, Bal26 and Du422.1; Figure S2C). Then, rectal biopsies collected at baseline were challenged with HIV-1 viruses containing 3 different Env sequences from clades B and C; explants from both SEA and CPT participants were susceptible to these viruses (Figure 4D). There was slightly less HIV-1 replication in SEA biopsies compared to CPT biopsies with the 3 viruses (Van Elteren test p=0.012), but most challenges in the absence of bn-Ab led to HIV-1 replication >140 AUC.

Next, we examined HIV-1_Bal26_ replication in samples collected after the last infusion to assess the ability of infused VRC01 to protect explants. Consistent with high and equivalent VRC01 levels at Cmax (Figure 4A), rectal biopsies from both regions were mostly protected from ex-vivo HIV-1_Bal26_ challenge at 2 weeks post-last infusion (Figure 4E). However, at 6 weeks post-last infusion, most CPT explants had high HIV-1_Bal26_ replication (median 10mg/kg ×4, 141 RLU; median 30mg/kg ×4, 135 RLU; Figure 4F), resembling baseline results (Figure 4C). Consistent with higher, yet insufficient VRC01 levels, SEA samples had lower HIV-1_Bal26_ replication (median 10mg/kg ×4, 128 RLU; median 30mg/kg ×4, 111 RLU). These results suggested that geographic differences in rectal VRC01 levels could have functional impact.

Having found geographic differences in FcRn promoter VNTRs (Figure 4B and 4C) and microbiome composition (Figure 2D, 2E, 2F), we explored the contribution of these geographically correlated factors to VRC01-mediated protection. At 6 weeks post-infusion, rectal biopsies from 10mg/kg VRC01×4 recipients with VNTR3/VNTR3 genotypes trended lower in HIV-1_Bal26_ replication (median 128.5 RLU) than those of VNTR2/VNTR3 participants (median 141 RLU; Figure S2D), consistent with the increased VRC01 levels present in VNTR3/VNTR3 individuals (Figure 4A). To explore a potential role of the microbiome, we selected *Prevotella* abundance, as some species in this genus are associated with local inflammation in the oral and intestinal mucosa,^28^ potentially leading to faster clearance of bn-Abs. VRC01 levels at 6 weeks post-last infusion were lower in the rectal secretions of *Prevotella+* bn-Ab recipients compared to *Prevotella-* (Figure S3A). However, there were no apparent differences for VRC01 levels in serum and rectal biopsies (Figure S3A) and for HIV-1 replication in rectal explants (Figure S3B). Together, these findings suggest that *Prevotella* abundance was not strongly associated with the geographic differences in VRC01 levels.

### VRC01 and VRC01LS levels in different compartments by treatment group

To assess differences in bn-Ab concentrations among different compartments, we generated bn-Ab kinetic curves for serum, rectal secretions and semen from each study participant, including timepoints before and after each infusion (Figure 5A). Whereas VRC01 in serum at week 14 post last infusion was above baseline measurements, it was below detection in mucosal compartments. In comparison, the bn-Ab was detectable in VRC01LS recipients in all compartments through week 53 post-last infusion. In rectal biopsies, we confirmed these bn-Ab kinetics by IHC (Figure S4).

Because we collected serum, rectal secretions and semen at 2 (Cmax) and 6 weeks after first, second and fourth VRC01 infusion, we could investigate any signs of bn-Ab accumulation in these compartments after repeated infusions. There was no evidence of serum VRC01 accumulation in either dose group when we compared Cmax levels post-fourth versus post-first infusion (Figure S5A). We also observed no apparent differences in penetration into rectal secretions and semen for either dose group at those timepoints (Figure S5B). These findings suggest that the VRC01 dosing intervals (every 2 months) did not allow for accumulation in these compartments across multiple infusions. Comparisons for VRC01LS were not conducted due to the small sample size.

For rectal secretions, which had VRC01 levels closer to baseline, levels only correlated with serum at 6 weeks post-second infusion (Figure S5C, r=0.72 p=0.001). For semen, the levels correlated at 6 weeks after each infusion (first infusion r=0.70 p<0.001; second infusion r=0.49 p=0.049; fourth infusion r=0.83 p<0.001), but not at Cmax (Figure S5C). This indicated that blood VRC01 might require up to 6 weeks of the 8-week dosing interval to represent secretion levels.

### Dose proportionality in VRC01 mucosal PK

To assess differences between the VRC01 doses, we compared the half-life and bn-Ab levels at Cmax. At Cmax, the 30mg/kg VRC01 ×4 group had 2.1-2.6-fold more VRC01 in serum (p=0.008), rectal biopsies (p=0.011), rectal secretions (p=0.063), and semen (p=0.018) than the 10mg/kg VRC01 ×4 group (Figure 5B). The VRC01 half-life did not vary by dose, ranging from 16-28 days in serum, rectal biopsies and semen (Figure 5B). Rectal secretions had slightly wider Cmax and VRC01 half-life estimates, likely due to their low concentrations, which at Cmax were 2.5 times lower than those of rectal biopsies (Figure 5B, p<0.001). Overall, the differences in VRC01 levels paralleled the differences in dose between the two treatment groups in all compartments.

We also compared the protein and weight-normalized penetration of 30mg/kg VRC01 ×4 and 10mg/kg VRC01 ×4. No differences in the penetration into rectal biopsies, rectal secretions or semen as a percent of serum were observed among the VRC01 doses (Figure 5C).

### Comparisons between VRC01 vs. VRC01LS PK

At Cmax, 30mg/kg VRC01LS ×3 median levels were 3.2-4.1 fold higher than in VRC01 30mg/kg ×4 recipients in all compartments (Figure 5B), and these differences appeared to increase over time (Figure 5A). VRC01LS had a half-life of 64-73 days in all compartments analyzed (Figure 5B). Median 30mg/kg VRC01LS ×3 penetration at 6 weeks post-last infusion appeared similar to that of the VRC01 treatment groups (Figure 5C). We were unable to perform statistical comparisons between the VRC01LS and VRC01 treatment groups due to the small sample size of the VRC01LS group. Nevertheless, these results mirror the superior pharmacokinetic properties of VRC01LS in several mucosal compartments demonstrated after a single infusion,^11^ and indicate that the benefits are maintained after multiple infusions 3 months apart.

### HIV-1 inhibitory activity ex vivo of infused VRC01 and VRC01LS in the rectal mucosa

We examined the functionality of the different multiple infusion bn-Ab regimens by challenging rectal biopsies from the infused participants ex vivo, regardless of sex and geographic region. We used HIV-1 strains that vary in their ability to be neutralized by VRC01 in an in vitro TZM-bl assay as indicated in Figure 6A: HIV-1_Bal26_ (very sensitive to VRC01/VRC01LS), HIV-1_1086_ (moderate sensitivity) and HIV-1_Du422.1_ (resistant). We binned the HIV-1 replication results by time from last infusion, regardless of whether the participant had missed prior infusions, to facilitate statistical comparisons. All participant biopsies demonstrated susceptibility to these viruses at baseline (Figure 6B). Compared to baseline infectivity, biopsies from the 10mg/kg VRC01 ×4 group showed a short-term reduction in replication of HIV-1_Bal26_ at Cmax (Figure 6B, top left panel). The 30mg/kg VRC01 ×4 group also showed significant reduction in HIV-1_Bal26_ replication that lasted 6 weeks (Figure 6B, top center panel). Even at these high VRC01 concentrations early after infusion, however, protection was incomplete for some participants, passing the threshold of viral replication observed in biopsies with antiretrovirals (dashed threshold Figure 6B, top panels). On the other hand, inhibition of HIV-1_Bal26_ replication was observed out to 14 weeks for all three participants in the VRC01LS group (Figure 6B, top right panel). Thus, we concluded that infused VRC01 provided partial and temporary protection against HIV-1_Bal26_ ex vivo challenges.

We conducted a modified Kaplan-Meier analysis to compare the probability of protection against HIV-1_Bal26_ in the three treatment arms (Figure 6C). In this analysis, we accounted for the time since each participant had received their last infusion. Most participants in the 10mg/kg (p=0.010) and 30mg/kg VRC01 ×4 (p=0.006) treatment groups lost protection significantly earlier than those in the 30mg/kg VRC01LS ×3 group (Figure 6C). No significant differences were observed between the two VRC01 arms (p=0.657; Figure 6C). Whereas biopsies from fewer than 25% of participants in the 10mg/kg and 30mg/kg VRC01 ×4 groups were protected from HIV-1_Bal26_ throughout the 8 week dosing interval, up to 80% of biopsies from participants in the 30mg/kg VRC01LS ×3 arm had bn-Ab levels capable of preventing HIV-1 _Bal26_ replication for at least 24 weeks (Figure 6B and 6C).

We also analyzed whether bn-Ab levels in biopsies from the three treatment groups were capable of inhibiting HIV-1 replication in response to challenges with HIV-1_1086_ and HIV-1_Du422.1_ (Figure 6B). As expected, no inhibition of HIV-1_Du422.1_ replication was observed in the three treatment groups, confirming the susceptibility of the biopsies to this VRC01-resistant virus. Likewise, no inhibition was observed against HIV-1_1086,_ suggesting that VRC01-mediated protection against this virus requires concentrations higher than the those achieved in rectum after the IV infusions. Thus, although rectal bn-Ab levels and partial functionality were confirmed against HIV-1_Bal26_ in the three treatment arms, the levels achieved were insufficient against the other two HIV-1 viruses. This indicates broader and more potent antibodies will be required for protection against diverse HIV-1 strains.

## Discussion

All current bn-Ab-based strategies for HIV-1 prevention rely on repeated infusions to achieve sustained, high bn-Ab levels. Our studies demonstrate that repeated infusions of VRC01 at 10mg/kg or 30mg/kg, and VRC01LS at 30mg/kg were well tolerated and reach mucosal compartments such as the lower intestine tissue and semen. We found no evidence of intestinal microbiome alterations after infusion of these bn-Abs in study participants without HIV from RSA and USA. This suggests that 10mg/kg and 30mg/kg infusions of VRC01 and VRC01LS do not disrupt FcRn transport of endogenous IgG antibodies in the rectal mucosa.

We observed a 2.1-2.4-fold increase in the Cmax of VRC01 30mg/kg ×4 compared to the VRC01 10mg/kg ×4 treatment group, with half-lives in serum, rectal and seminal compartments that resemble other IgG1 antibodies.^59^ Both multiple-infusion VRC01 doses mediated short-term, partial protection in ex-vivo challenge assays, particularly at Cmax against HIV-1_Bal26_, a strain that is highly sensitive to VRC01 neutralization. These results confirmed the functionality of infused VRC01 in the rectal mucosa after repeated infusions.

However, the lack of activity against HIV-1_1086_ at all tested timepoints indicates the breadth and concentrations achieved in the rectal mucosa are insufficient to protect against a virus with intermediate sensitivity, and the waning of protection against HIV-1_Bal26_ by 6 weeks post-last infusion indicates that the concentrations achieved are insufficient for durable protection against even a highly sensitive virus over the entire 8-week infusion interval. These findings are consistent with the AMP efficacy trial results, which demonstrated75% efficacy against viruses with IC80<1μg/ml, and minimal efficacy against viruses with higher IC80s.^4^ They also align with the AMP estimates of 68-34% protection against HIV-1 in the first 4 weeks post-infusion and decaying protection of 35-7% in the last 4 weeks of the interval.^20^ Thus, our ex-vivo explant challenge approach may help to model the breadth and durability of in vivo protection after bn-Ab infusions. This approach is advantageous in that it can permit testing of future infused bn-Ab combinations against HIV-1 and provide estimates of protection in samples from smaller phase 1 trials. Limitations of this approach are that the rectal collections can only be taken in people with low vulnerability to HIV, who can follow abstinence recommendations post-collection, and may not represent some characteristics of those with greater vulnerability; for example, those who practice comdomless RAI have increased mucosal inflammation and microbiome alterations.^60–62^ Additionally, a limited number of viral strains can be tested, not representing the full diversity of circulating strains.^63^

Paired comparisons from serum and mucosal secretions suggest no differences in the Cmax of VRC01 in serum, rectal secretions and semen after the first and fourth infusions. Similar results have been described for serum in population PK models of infused VRC01 among AMP participants free of HIV.^20,21^ In these multiple infusion treatment groups, we were unable to assess accumulation in rectal tissue in paired samples, as no biopsies were collected after the first infusion. However, when compared to previously published data for bn-Ab concentrations in rectal biopsies after one 30mg/kg infusion of VRC01 in men free of HIV-1,^11^ VRC01 30mg/kg ×4 had a similar Cmax and half-life in rectal biopsies. Comparing one and multiple infusions, there were also no differences in VRC01 localization and percent penetration into rectal tissue, secretions, and semen. Consistent with a 16-28 day half-life, these results suggested that an eight-week dosing cycle for VRC01 is not likely to allow for accumulation in serum, intestinal mucosa or semen. In line with this finding, a recent population PK study that accounts for the exact time post-VRC01 infusion at each visit window, was able to combine single and multiple infusion data without having to include an accumulation factor to model bn-Ab concentrations in blood and intestinal compartments.^64^

Our study also addresses some key questions of bn-Ab biodistribution in the female rectal compartment, as RAI carries increased risk of HIV acquisition among women^8–10,14^ and the practice has grown among women globally.^65^ We did not find differences among women and men in VRC01 levels, half-life, penetration and localization into rectal compartments, after adjustment for dose and body weight. Although it will be important to confirm these findings with other HIV-1 bn-Abs, our data suggest that immunoprophylaxis with VRC01 may function similarly for both sexes in the rectal compartment. Of note, a lack of sex-specific differences was also seen for the Tixagevimab/Cilgavimab Ab combination formulated for the prevention of infection with SARS-CoV-2,^66^ which also replicates in the intestine.^67^ This contrasts with autoimmune immunotherapies where males have increased clearance of bn-Abs and less efficacy in controlling gastrointestinal inflammation.^15–19^ Thus it is possible that sex-specific components depend on the specificity of the antibodies in question, and/or whether they target endogenous or viral proteins.

When we compared geographic regions, we observed slightly decreased VRC01 half-life among CPT residents in serum, rectal biopsies and semen, with lower VRC01 levels in these mucosal compartments 14 weeks post-last infusion when compared to SEA participants. No differences in Cmax were seen among the two geographic regions, suggesting that this is not a consequence of the differences in total IgG normalization, dose delivery, or bn-Ab manufacturing issues (participants in both geographic regions received the same bn-Ab lot). Rather, our data suggest that the slower decay of VRC01 among SEA participants may be associated with the preponderance of the VNTR3/VNTR3 genotype among SEA participants, which is associated with increased FcRn transcription, protein levels and Ab recycling function.^55,57,68^ Our results suggest that assessments of the bn-Ab dose and dosing schedule in different geographic regions will be important to their global applicability. In fact, an earlier study indicated serum VRC01 PK parameters of MSM in the Americas in AMP were higher than those of sub-Saharan African women, including distribution volumes and elimination half-lives.^20,21^ Thus, our data indicate that factors associated with geographic region may be more important than sex in driving these differences.

Our findings suggest that some of the geographic factors could be genetic (such as FcRn VNTRs). Assessing how they impact LS-containing antibodies will be important for HIV prevention and treatment with bn-Abs. Also, it will be of interest to disentangle whether in addition to genetics, other geography-linked environmental factors such as microbiome, diet and intestinal inflammation can affect bn-Ab PK. Certainly, some SEA participants with VNTR2/VNTR3 genotypes had high VRC01 levels despite their phenotype, suggesting additional components contributing to the inter-personal variability in VRC01 PK. Our limited evaluation of *Prevotella* abundance suggest that this genus was not associated with the geographic differences in VRC01 levels; but we were unable to address all nine bacterial differences among CPT and SEA participants, due to the limited sample size. Future investigations in larger cohorts may be better able to investigate this potential relationship.

Lastly, although the number of participants receiving the VRC01LS 30mg/kg ×3 regimen was limited, it provided a 3.2-4.1 fold increase in Cmax compared to the VRC01 30mg/kg ×4 regimen in the serum, rectal and seminal compartments. The VRC01LS 30mg/kg ×3 regimen also had a 3-fold increase in half-life, comparable to what we have previously demonstrated for serum and mucosa after single infusions in men.^5,11,64^ Additionally, VRC01LS-mediated protection in rectal ex-vivo HIV-1 challenges extended to 14 weeks post-last infusion against HIV-1_Bal26_, confirming the functionality of the bn-Ab against sensitive viruses over this extended interval. Together these findings confirm the enhanced properties of LS-modified antibodies in serum,^5,69^ and demonstrate that they lead to functional improvements at the rectal mucosa.

Of note, the VRC01LS 30mg/kg ×3 regimen in two study participants was still insufficient for protection in the rectal compartment against HIV-1_1086_ challenge. This indicates that the 3-4 fold PK improvements of the LS modification alone may be insufficient to achieve protection against viruses with intermediate sensitivities. This result is consistent with statistical modeling from AMP suggesting that to achieve 90% prevention efficacy, VRC01 concentrations would need to be 200-fold above the *in vitro* 80% serum neutralization concentration for the acquired viruses.^70^ Thus, in addition to the LS improvements, broader and more potent bn-Ab combinations, such as the ones currently in phase one trials,^71–76^ will be needed to achieve protection against currently circulating HIV-1 strains.^70^

## Data Availability

The processed numerical data for each figure and custom code used to analyze it are available upon request from the corresponding author. The numerical data underlying the findings of this manuscript is publicly available via the public-facing HVTN site. Additional data and analyses generated in this study are provided in the Supplementary Information and can be made available with explicit permissions from the HVTN, ethics committees and by contacting the corresponding author.

https://www.hvtn.org/scientific-programs/scientific-programs-overview/hvtn-trials.html

## Resource Availability

All individual participant data have been de-identified. The raw participant information data of individuals is protected by privacy laws and ethics regulations. The processed numerical data for each figure and custom code used to analyze it are available upon request from the corresponding author and will be made available at Harvard Dataverse upon publication of the peer-reviewed manuscript. The numerical data underlying the findings of this manuscript is publicly available via the public-facing HVTN site https://www.hvtn.org/scientific-programs/scientific-programs-overview/hvtn-trials.html. Additional data and analyses generated in this study are provided in the Supplementary Information and can be made available with explicit permissions from the HVTN, ethics committees and by contacting the corresponding author.

## Acknowledgements

We thank the study participants for their interest and contribution to this study. Thanks to all the site clinicians and staff made the study possible. Thanks to the product developers at the NIH VRC, including J. Ledgerwood and L. Gama for expert advice. We appreciate the efforts of the HVTN 116 protocol team including B. Graham, J. Hutter, O. Ho, M. Gross, M. Brandon, R. Laboy, D. Atkins, L. Purdue, A. Isaacs, M. Jones, C. Karg, C. Gregor, D. Reynolds, B. Perumaul, E. Nkwopara, M. Rattley, G. Escamilla, R. Jensen, G. Broder, B. Katemba, E. Schwab and C. Sopher for their clinical, operational and regulatory, community and trial design expertise. We thank J. Rathmann, C. Moore, and C. Whittaker for performing the ADA assays. We thank J. Cheney and D. Geraghty for DNA isolation and the FcRn sequencing. Thanks to X. Che, W. Shi, L. Serebryanny for their expertise with Singulex and K. Westerberg for technical help with biopsy preservation and media changes. Thanks to A. Koene, T. Goodpaster, M. Haraguchi for technical advice on immunohistochemistry. We also acknowledge the data management efforts from E. Goosmann and S. Thiebaud. We appreciate the contributions of S. Voght in figure composition and critical reading of the manuscript.

Research reported in this publication was supported by the National Institute of Allergy and Infectious Diseases of the National Institutes of Health under award numbers UM1 AI069481 (MJM), UM1 AI068618 (MJM), UM1 AI069519 (LGB), UM1 AI068635 (YH) and UM1 AI068614. Funding to the Vaccine Research Center for this study was provided by the Intramural Research Program of the National Institute of Allergy and Infectious Diseases, National Institutes of Health. Microbiome studies were supported by the Vaccine and Infectious Diseases Division Microbiome Initiative from Fred Hutchinson Cancer Center (MPL and SS). Immunohistochemistry instrumentation and resources were also supported by the Experimental Histopathology and Cell Imaging Shared Resources of the Fred Hutch/University of Washington Cancer Consortium (P30 CA015704). Virologic reagents were generated with the support of Gates Foundation, Comprehensive Antibody Vaccine Immune Monitoring Consortium (INV-036842; CO). The content is solely the responsibility of the authors and does not necessarily represent the official views of the National Institutes of Health.

## Author Contributions

MPL wrote the initial draft of the manuscript; MPL, YH, RDA, CP, JRM, and MJM revised and edited the draft, and all authors reviewed and approved the final manuscript. MPL, RDA, YH, PM, LBF, JRM, ABM, SS, LGB, and MJM conceived and designed the clinical and laboratory studies. MPL, RDA, SN, MP, MC, BL, AN, ZMT, GJM, HG, RG, HC, TLF, SP and SS performed the experiments and analyses under the supervision of DNF, EAN ABM, SN and MJM. CO provided the viruses used for ex-vivo challenge. MPL, RDA, LBF YL, YH, SS, and OH contributed data curation and quality control review. YH, YL, OH, and VV provided statistical analysis and visualization aids. PM, CAP, JC, YS, PG, ST, JM, LGB and MJM supervised the clinical aspects of the trial. JRM developed the monoclonal antibodies tested and the idiotypic reagent for detection. The authors providing financial resources are listed in the acknowledgments.

