## Supplemental Table 1 and Supplemental Figures 1-5 for "Intravenously delivered antibodies VRC01 and VRC01LS to humans partially protect rectal tissue after ex-vivo HIV-1 challenges (HVTN 116)"


M.P. Lemos, *et al.*


### Supplemental Items:

- Table S1
- Figures S1 – S5

**Table S1. Demographic characteristics of participants in the three multiple infusion groups of HVTN 116.** Sex and total enrolled are described in each treatment group: VRC01 10mg/kg ×4 (orange), VRC01 30mg/kg ×4 (purple) and VRC01LS 30mg/kg ×3 (green line), including participants who did not donate rectal samples but contributed to safety endpoints. The denominator to calculate % in semen donations, sex and contraceptive use are the participants donating at least one rectal sample. Race and ethnicity demographics, body weight, and age are for participants who donated rectal samples, separated by geographic site.

| **Infusion Groups** | **VRC01 10mg/kg ×4** | | **VRC01 30mg/kg ×4** | | **VRC01LS 30mg/kg ×3** | |
| --- | --- | --- | --- | --- | --- | --- |
| **Sex** | Female | Male | Female | Male | Female | Male |
| **Total Enrolled n** | 13 | 10 | 13 | 10 | 3 | 4 |
| **Total donating at least one rectal sample within visit window n (%)** | 8 (61.2%) | 10 (100%) | 7 (53.8%) | 10 (100%) | 1 (33%) | 4 (100%) |
| **Total donating at least one semen sample within visit window n (%)** | NA | 10 (100%) | NA | 10 (100%) | NA | 4 (100%) |
| **Location Seattle** | 8 | 5 | 6 | 5 | 1 | 2 |
| **Race n (%)** | | | | | | |
| Asian | 0 (%) | 0 (%) | 1 (16.6%) | 1 (10%) | 0 (%) | 0 (%) |
| African American | 1 (12.5%) | 1 (10%) | 0 (%) | 1 (10%) | 0 (%) | 1 (25%) |
| White | 6 (75%) | 3(30%) | 2 (33.3%) | 3(30%) | 1 (100%) | 1 (25%) |
| Multiple | 1 (12.5%) | 0 (%) | 3 (50.0%) | 0 (%) | 0 (%) | 0 (%) |
| Other | 0 (%) | 1 (10%) | 0 (%) | 0 (%) | 0 (%) | 0 (%) |
| **Ethnicity n (%)** | | | | | | |
| Hispanic/Latino | 0 (0%) | 1 (10%) | 0 (0%) | 0 (%) | 0 (%) | 0 (0%) |
| **Location Cape Town** | 0 | 5 | 1 | 5 | 0 | 2 |
| **Race n (%)** | | | | | | |
| Black | 0% | 5 (50%) | 1 (16.6%) | 5 (50%) | 0 (%) | 2 (50%) |
| **Body Weight (Kg) Median (IQR)** | 84.7 (61.5-98.8) | 66.2 (59.1-73.5) | 66.5 (63.3-77.7) | 69.1 (67.6-75.3) | 66.6 | 88.3 (78.5-90.4) |
| **Age (Years) Median (IQR)** | 27.5 (27-31) | 33.5 (31.3-41.3) | 27 (23.5-30.5) | 28.5 (26.3-38.5) | 30 | 35 (31.5-38.5) |
| **Hormonal Contraceptives N (%)** | 5 (62.5%) | NA | 3 (42.9%) | NA | 1 (100%) | NA |

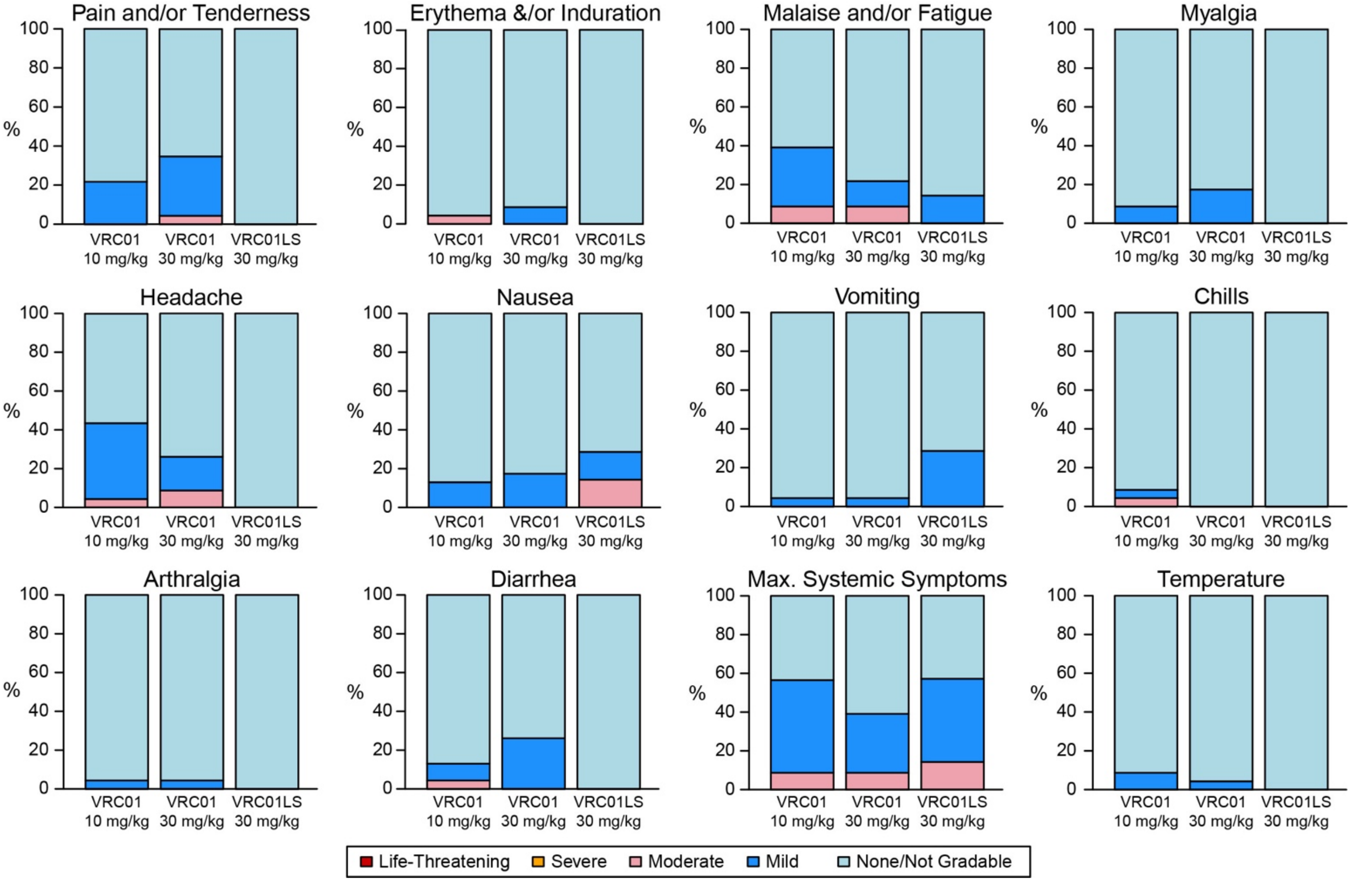


**Figure S1. Safety assessments after infusions.** Solicited local and systemic reactogenicity in the multiple infusion groups of HVTN 116 (24 males, 29 females). Each graph shows the percent of total Life Threatening (red), Severe (yellow), Moderate (pink), Mild (blue) and None/non-gradable effects after the bn-Ab infusions. Maximum systemic symptoms combine malaise, fatigue, myalgia, headache, chills, nausea, vomiting, arthralgia and diarrhea after any of the infusions**.**

**A**

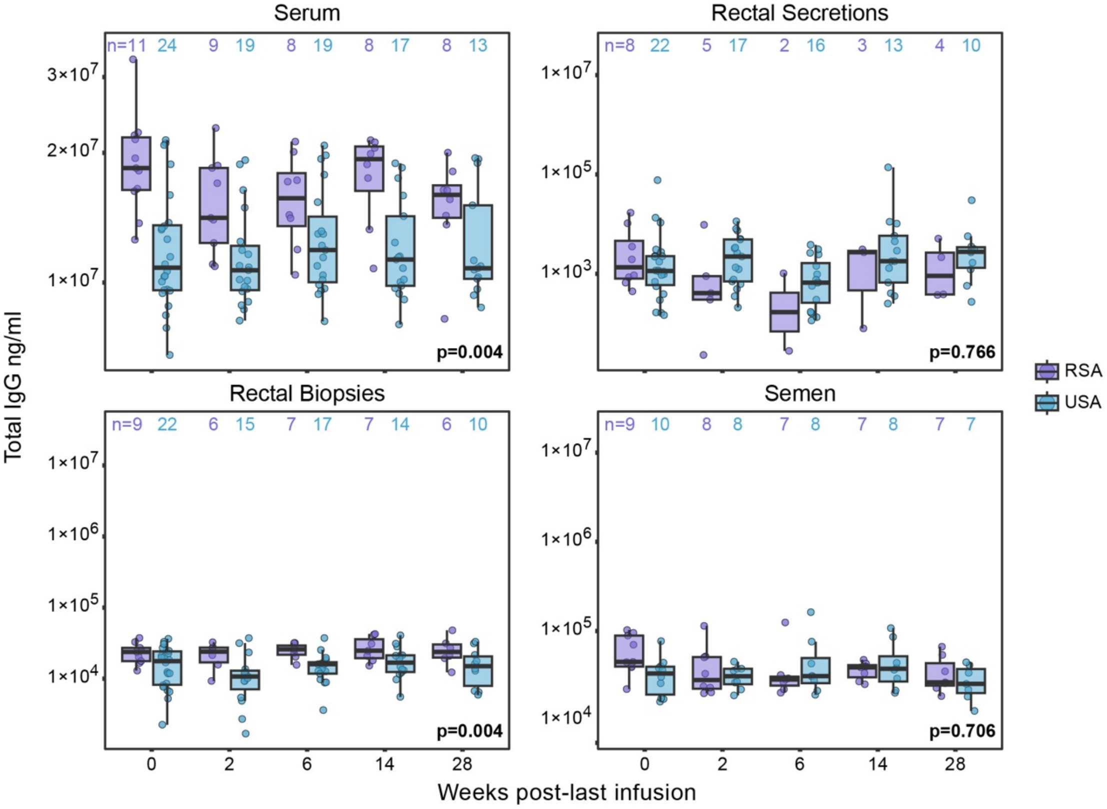



**B**

| Compartment | Weeks post infusion interval | Median days of collection | |
| --- | --- | --- | --- |
| | | **USA participants** | **RSA participants** |
| Serum | 2 | 7 | 9 |
| | 6 | 42 | 42 |
| | 14 | 91 | 87 |
| | 28 | 189 | 186 |
| Rectal Biopsy | 2 | 8 | 9 |
| | 6 | 42 | 42 |
| | 14 | 91 | 87 |
| | 28 | 190 | 183 |
| Rectal Secretions | 2 | 8 | 10 |
| | 6 | 42 | 39 |
| | 14 | 89 | 87 |
| | 28 | 189 | 186 |
| Semen | 2 | 9 | 9 |
| | 6 | 41 | 42 |
| | 14 | 89 | 87 |
| | 28 | 191 | 188 |

**C**

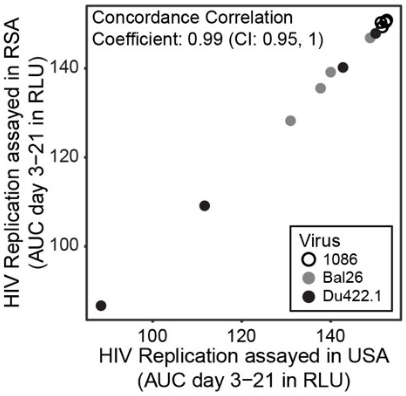



**D**

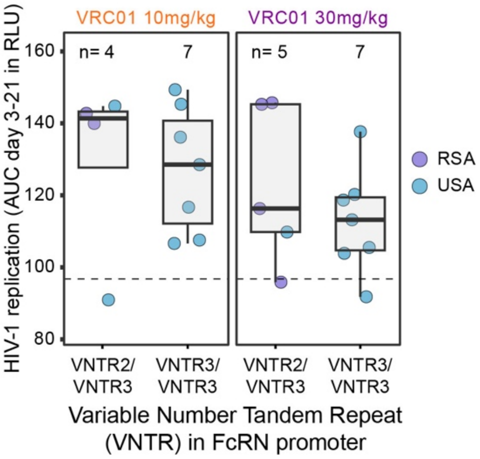

**Figure S2. Additional analysis of VRC01 recipients from two distinct geographic sites.** A) Total IgG concentrations examined 0-28 weeks post-last infusion (both the 10mg/kg ×4 and the 30mg/kg ×4 groups). Participants from RSA (purple) vs. USA (blue) were compared at different timepoints post-last infusion in serum (top panel), rectal biopsies (second panel from the top), rectal secretions (third panel from the top) and semen (bottom panel). Wilcoxon p-values with FDR adjustment indicate overall differences among all timepoints. The n at the top of each panel is the number of samples measured at each timepoint for each geographic region. B. Median days of collection for the samples analyzed in Figure 4A, by geographic region and sample type. C. Concordance in HIV-1 replications measurements (nanoluc assays) conducted in USA and RSA. Concordance in the nanoluc assay was assessed using supernatants from ex-vivo challenge assays from 10 USA participants. Each assay had challenges with 3 different viruses: HIV-$1_{Bal26}$ (gray circles), HIV-$1_{1086}$ (white circles), HIV-$1_{Du422.1}$ (black circles). Supernatants from these cultures were shipped to RSA and re-assayed in the CHIL laboratory with local technicians and equipment. Concordance between USA and RSA results was 0.999 (CI 0.95-1.00). D. Ex-vivo infection of rectal biopsy explants from the most dominant FcRn promoter VNTR genotypes at 6 weeks post-last infusion. Ex-vivo HIV-1 challenges of biopsy explants from RSA (purple) and USA (blue) were challenged with HIV-$1_{Bal26}$ (VRC01 IC80=0.016µg/ml). Rectal samples were from VRC01 10mg/kg ×4 (orange heading, left panel) or 30mg/kg ×4 (purple heading, right panel) recipients who received the last infusion. Dashed line indicates background luminescence of explants treated with antiretrovirals, indicating no viral replication.

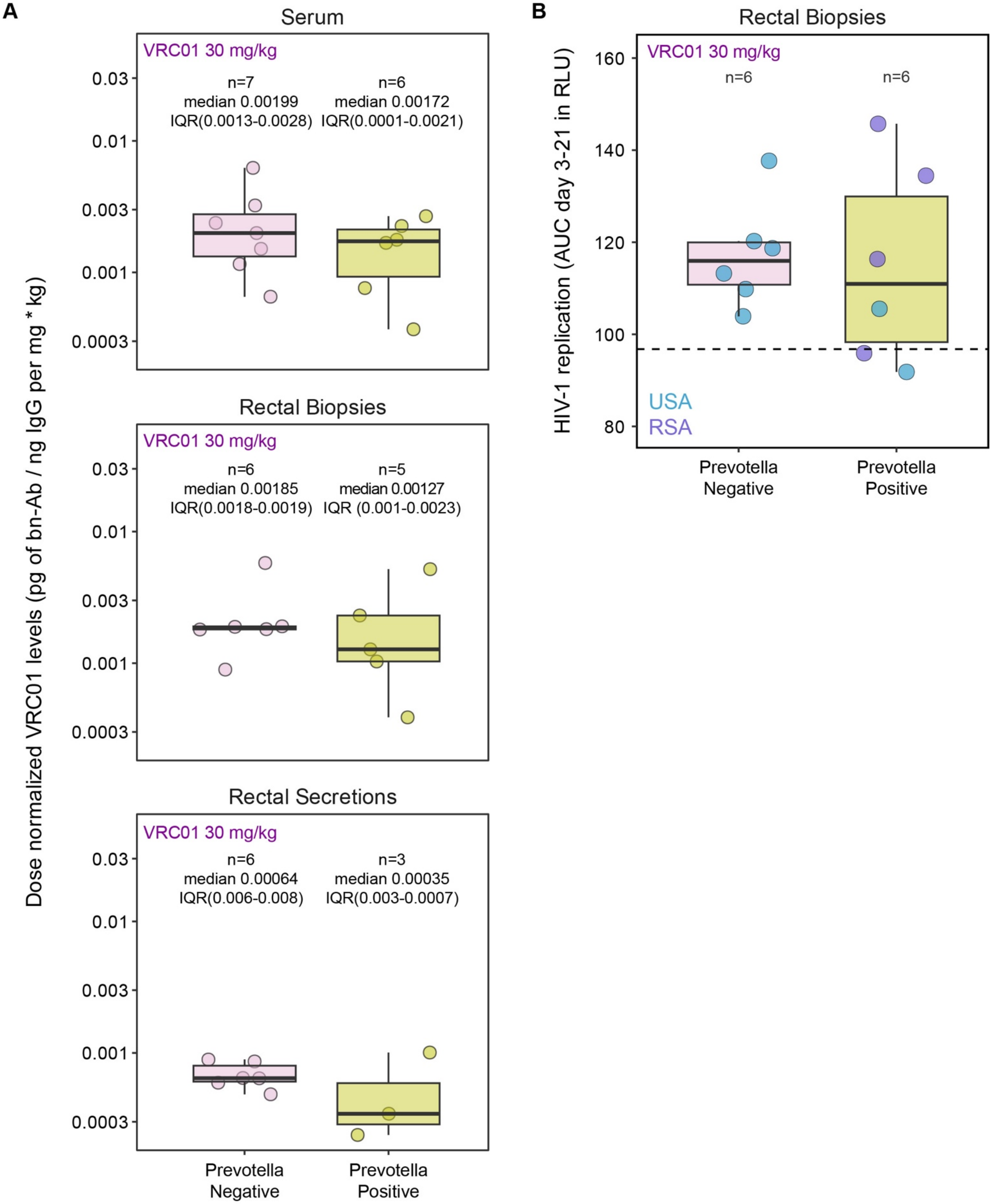


A
Dose normalized VRC01 levels (pg of bn-Ab / ng IgG per mg * kg)
Serum
VRC01 30 mg/kg
n=7
median 0.00199
IQR(0.0013-0.0028)
n=6
median 0.00172
IQR(0.0001-0.0021)
0.03
0.01
0.003
0.001
0.0003
Rectal Biopsies
VRC01 30 mg/kg
n=6
median 0.00185
IQR(0.0018-0.0019)
n=5
median 0.00127
IQR (0.001-0.0023)
0.03
0.01
0.003
0.001
0.0003
Rectal Secretions
VRC01 30 mg/kg
n=6
median 0.00064
IQR(0.006-0.008)
n=3
median 0.00035
IQR(0.003-0.0007)
0.03
0.01
0.003
0.001
0.0003
Prevotella Negative
Prevotella Positive
B
HIV-1 replication (AUC day 3-21 in RLU)
Rectal Biopsies
VRC01 30 mg/kg
n=6
n=6
160
140
120
100
80
USA
RSA
Prevotella Negative
Prevotella Positive

**Figure S3. Analysis of VRC01 recipients having or lacking *Prevotella* in their stool.** A) Dose and IgG normalized VRC01 levels examined in *Prevotella* positive (yellow) and *Prevotella* negative (pink) participants from both VRC01 groups at 2-28 weeks post-last infusion. Serum (top panel), rectal biopsies (second panel from the top), rectal secretions (third panel from the top) were assessed. Number of participants (n), half-lives (median and IQR) are colored for each *Prevotella* group. B) Ex-vivo infection of rectal biopsy explants from *Prevotella* positive and negative participants at 6 weeks post-last infusion. Ex-vivo HIV-1 challenges of biopsy explants from RSA (purple) and USA (blue) were challenged with $\text{HIV-1}_{\text{Bal26}}$ (VRC01 IC80=0.016μg/ml), Rectal samples were from 30mg/kg ×4 (purple heading) recipients who received the last infusion, because only that VRC01 group has microbiome data. Dashed line indicates background luminescence of explants treated with antiretrovirals, indicating no viral replication.

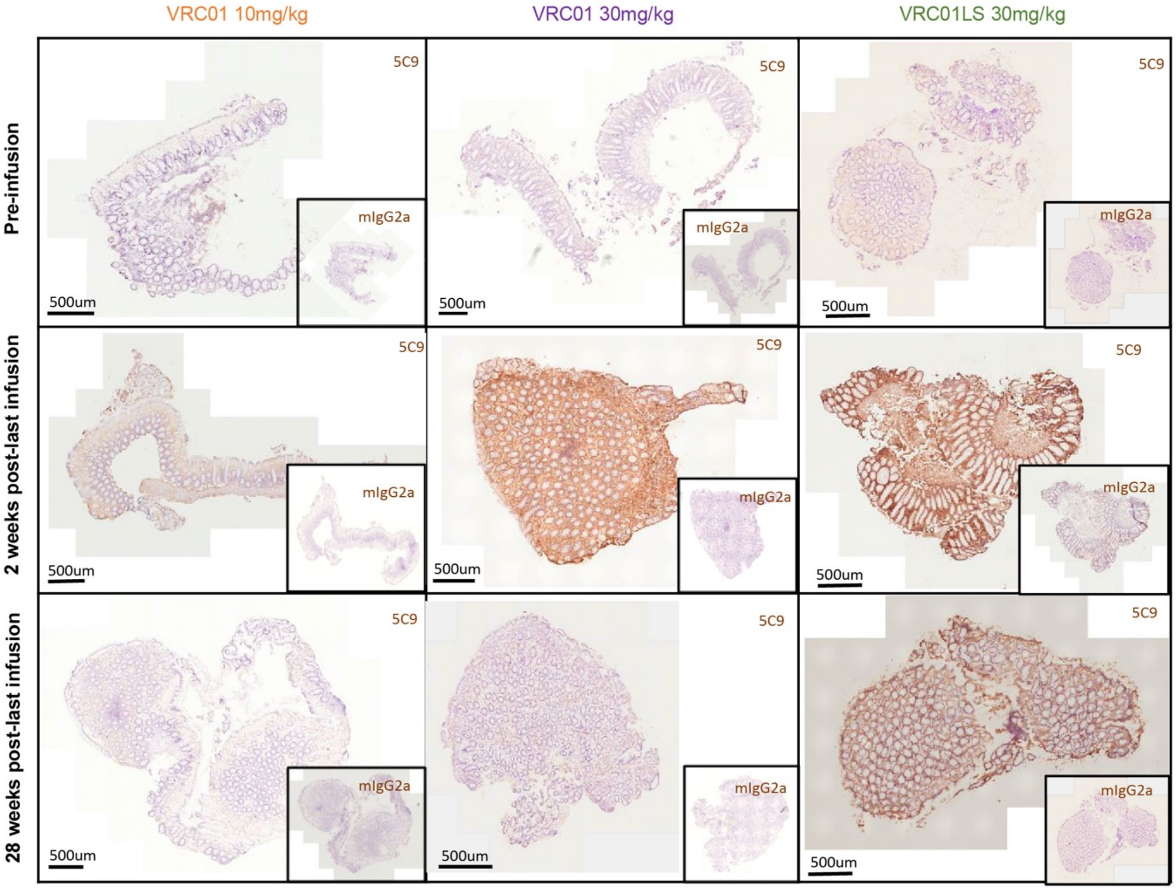


**Figure S4. Immunohistochemistry of rectal tissue from participants in the multiple infusion treatment groups.** Representative rectal biopsies from participants receiving VRC01 10mg/kg ×4 (orange; left column) VRC01 30mg/kg ×4 (purple; middle column) and VRC01LS 30mg/kg ×3 (green; right column) were sectioned (4 µm) and stained with 5C9 (VRC01 and VRC01LS detection) or mouse IgG2a (isotype control; small insets), followed by anti-mouse IgG-DAB (brown staining), and counterstained with hematoxylin (blue). All images were acquired on the TissueFAXS microscope in bright field using a 10× objective and identical exposure times. Whole tissue section images indicate 5C9 staining of VRC01 or VRC01LS with 500 µm measurements to indicate the size of the tissue section analyzed; inset images are consecutive sections to the 5C9 stains, stained with mouse IgG isotype control. Sections depicted are from pre-infusion (baseline; top row), Cmax (middle row) and 28 weeks post-last infusion (bottom row).

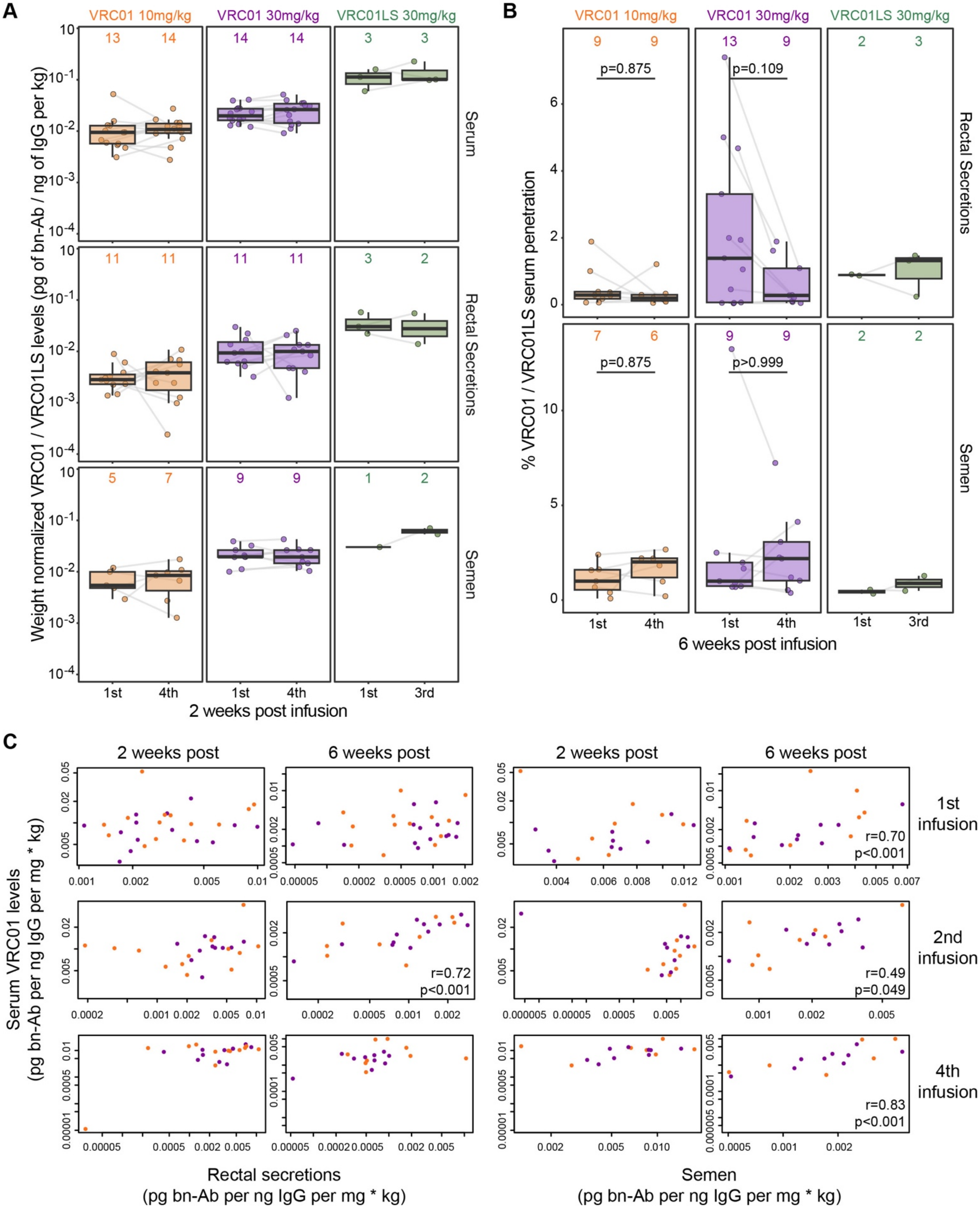

A
Weight normalized VRC01 / VRC01LS levels (pg of bn-Ab / ng of IgG per kg)
VRC01 10mg/kg
VRC01 30mg/kg
VRC01LS 30mg/kg
Serum
13 14
14 14
3 3
10 $10^{-1}$ $10^{-2}$ $10^{-3}$ $10^{-4}$
Rectal Secretions
11 11
11 11
3 2
10 $10^{-1}$ $10^{-2}$ $10^{-3}$ $10^{-4}$
Semen
5 7
9 9
1 2
10 $10^{-1}$ $10^{-2}$ $10^{-3}$ $10^{-4}$
1st 4th
1st 4th
1st 3rd
2 weeks post infusion
B
% VRC01 / VRC01LS serum penetration
VRC01 10mg/kg
VRC01 30mg/kg
VRC01LS 30mg/kg
Rectal Secretions
9 9
p=0.875
13 9
p=0.109
2 3
6 4 2 0
Semen
7 6
p=0.875
9 9
p>0.999
2 2
10 5 0
1st 4th
1st 4th
1st 3rd
6 weeks post infusion
C
Serum VRC01 levels
(pg bn-Ab per ng IgG per mg * kg)
2 weeks post
6 weeks post
2 weeks post
6 weeks post
1st infusion
0.05 0.02 0.005
0.001 0.002 0.005 0.01
0.01 0.002 0.0005
0.00005 0.0002 0.0005 0.001 0.002
0.05 0.02 0.005
0.004 0.006 0.008 0.012
0.01 0.002 0.0005
0.001 0.002 0.003 0.005 0.007
r=0.70
p<0.001
2nd infusion
0.02 0.005
0.0002 0.001 0.002 0.005 0.01
0.002 0.0005
0.0002 0.0005 0.001 0.002
r=0.72
p<0.001
0.02 0.005
0.000005 0.00005 0.0005 0.005
0.002 0.0005
0.001 0.002 0.005
r=0.49
p=0.049
4th infusion
0.01 0.0005 0.00001
0.00005 0.0005 0.002 0.005
0.005 0.0001
0.00005 0.0002 0.0005 0.002 0.005
0.01 0.0005 0.00001
0.002 0.005 0.010
0.005 0.0001 0.000005
0.0005 0.001 0.002
r=0.83
p<0.001
Rectal secretions
(pg bn-Ab per ng IgG per mg * kg)
Semen
(pg bn-Ab per ng IgG per mg * kg)

**Figure S5. Comparison bn-Ab levels after one and multiple infusions.** A) Weight and IgG normalized levels of VRC01/VRC01LS at Cmax in serum (top tow), rectal secretions (middle row) and semen (bottom row). Timepoints 2 weeks after the first and final infusion were graphed for VRC01 10mg/kg ×4 (orange, left column), VRC01 30mg/kg ×4 (purple; middle column). and VRC01LS 30mg/kg ×3 (green; right column). B) Protein normalized bn-Ab mucosal penetration (as a % of serum) among the treatment groups after a single ($1^{st}$) and multiple infusions. Penetration in rectal secretions (top row) and semen (bottom row) was compared among VRC01 10mg/kg ×4 (orange), VRC01 30mg/kg ×4 (purple) and VRC01LLS 30mg/kg ×4 (green) at 6 weeks post-fist and last infusion (to allow equilibrium between mucosa and serum). P-values are Wilcoxon tests adjusted for multiple comparisons. C) Correlations between serum VRC01 levels and those in rectal secretions or semen after multiple infusions. Dose and IgG normalized levels of VRC01 were correlated at Cmax and 6 weeks post-last infusion since those levels were consistently quantifiable in VRC01 10mg/kg (orange dots) and 30mg/kg (purple dots) recipients. Correlations were assessed after the first, second and fourth infusion. Significant ($p<0.05$) Spearman’s correlations are listed in the graph.
